# X chromosome-wide association studies of autoimmune diseases highlight immune pathways and a potential role for X inactivation escape

**DOI:** 10.64898/2026.12.09.26370040

**Authors:** Yu Fu, Pietro Della Briotta Parolo, FinnGen, Mikko Myllymäki, Matti Pirinen, Taru Tukiainen

## Abstract

The X chromosome (chrX) has long been implicated in autoimmune disease susceptibility through its enrichment of immune-related genes and the distinct dosage regulation through X chromosome inactivation (XCI). However, the contribution of common chrX variation to autoimmune risk has not been systematically characterized across diseases. Here, we analyzed common variation in chrX across 13 autoimmune diseases in 919,562 individuals from FinnGen and the UK Biobank. Univariate meta-analyses identified 12 loci across seven autoimmune diseases, while multivariate analysis of nine genetically correlated diseases identified additional associated loci, including four novel loci for coeliac disease not detected in the univariate analyses. Many associated loci implicated immune-related genes and pathways, including Toll-like receptor signaling. Cross-disease analyses showed broadly shared effects at immune-related loci such as a shared protective effect at *TASL* across rheumatoid arthritis, systemic lupus erythematosus, and Sjögren’s syndrome, fine-mapped to a single Finnish-enriched variant affecting chromatin accessibility. In contrast, other loci appeared organ-specific such as *PRKX*, a known XCI escapee, for autoimmune hypothyroidism. Altogether, ten loci mapped within or near genes previously reported to escape XCI. At the *PRKX* locus, the autoimmune hypothyroidism association colocalized with thyroid *PRKX* expression and was accompanied by female-biased patterns in disease risk, thyroid-stimulating hormone, and gene expression, alongside prior evidence of *PRKX* expression from the inactive X in thyroid tissue. Overall, our results provide a cross-disease map of autoimmune associations in chrX and support XCI escape at selected loci as a potential contributor to disease susceptibility and female-biased autoimmunity.

## Introduction

Autoimmune diseases occur when immune tolerance to self-antigens is disrupted, resulting in host tissue damage(*1*). Collectively, these diseases are estimated to affect approximately 5-10% of the population, and their burden continues to increase worldwide, particularly in highly industrialized countries(*2*, *3*). Many autoimmune diseases disproportionally affect women, who account for 60 – 90% of patients conditions such as autoimmune thyroid diseases and systemic autoimmune rheumatic diseases (*3–5*). Although this sex bias is well documented epidemiologically, its biological mechanisms remain incompletely understood.

Genome-wide association studies (GWAS) have advanced the understanding of the genetic architecture of autoimmune diseases by identifying hundreds of susceptibility loci and implicating genes and pathways central to immune functions(*1*, *6*). Many of the susceptibility loci are shared across autoimmune conditions. This genetic overlap is consistent with their frequent co-occurrence within individuals(*3*) and families(*7*), and points to shared biological pathways.

Despite the advances, genetic studies have focused largely on the autosomes. Although GWAS have identified several associations in the X chromosome (chrX) for individual autoimmune diseases(*8–16*), the contribution of common variation in chrX across autoimmune diseases has not been systematically characterized. ChrX is a compelling candidate for study, as it contains many immune-related genes, including genes in which rare variants cause monogenic immunodeficiencies with autoimmune characteristics, such as *FOXP3*(*17*), *CD40LG*(*18*), and *TLR7*(*19*). Further, the distinct biology of chrX may also be relevant for the female bias in autoimmune diseases. Females typically carry two copies of chrX, whereas males carry one. For cells with more than one copy of chrX, all but one chrX is transcriptionally silenced in early embryonic development through X chromosome inactivation (XCI). However, XCI remains partial. Approximately 15—25% of genes escape inactivation with expression from both copies of chrX in females, often resulting in female-biased expression, particularly for genes in the X-specific non-pseudoautosomal region(*20–23*). Several immune-related genes, including *TLR7*(*24*), *TASL*(*8*) and *CD40LG*(*25*), have been reported to escape XCI in human tissues or in cell lines and may contribute to the female predominated autoimmune risk. Together, these observations motivate a systematic investigation of how common genetic variation in chrX contributes to autoimmune susceptibility and to sex differences in disease susceptibility.

Here, we used large-scale biobank data from FinnGen and the UK Biobank (UKB) to evaluate the contribution of common variation in chrX to susceptibility across 13 common autoimmune diseases (Table S1): ankylosing spondylitis (AS), autoimmune hyperthyroidism (AIHyperT), autoimmune hypothyroidism (AIHypoT), coeliac disease (CD), Graves’ disease (GD), inflammatory bowel disease (IBD), multiple sclerosis (MS), primary sclerosing cholangitis (PSC), psoriasis, rheumatoid arthritis (RA), Sjögren’s syndrome (SjS), systemic lupus erythematosus (SLE) and Type 1 diabetes (T1D). Through disease-level meta-analyses, we found 12 loci associated with seven autoimmune diseases, and through multivariate analysis among genetically correlated autoimmune disease, we identified four additional novel loci associated with CD. The associated loci implicated established immune genes and pathways and showed both broadly shared and more disease-specific effects across autoimmune conditions, including convergent evidence for lysophosphatidylserine (LysoPS)-related G protein-coupled receptor signalling. Majority of the identified loci also mapped within or near genes reported to escape from XCI. Linking genetic findings to XCI biology, we highlight the autoimmune thyroid-specific *PRKX* locus, where a female-biased genetic effect was observed consistently from disease risk through to its underlying regulatory and physiological components. Together these findings suggest a possible role for escape from XCI in shaping sex differences in autoimmune disease susceptibility.

## Results

### Discovery of chrX loci associated with autoimmune diseases

To identify chrX loci associated with autoimmune diseases, we conducted chrX-wide fixed-effect meta-analyses of FinnGen R12 and UKB for 13 autoimmune diseases (919,562 individuals, 1718 – 81,718 cases). The meta-analyses included up to 263,690 chrX common variants (minor allele frequency (MAF) ≥ 0.01) in the non-pseudoautosomal region. Quantile–quantile plots for all meta-analyses are provided as Fig. S1.

Overall, we identified 16 per-disease associations (*P*-value < 1 × 10^-6^) across seven autoimmune diseases, mapping to 12 unique loci in chrX. Each association was represented by a lead variant, defined as the most significant variant in the region (Materials and methods). Eight associations reached genome-wide significance (*P*-value < 5 × 10^-8^) for three autoimmune diseases: five for AIHypoT, two for RA, and one IBD (Table 1; Fig. 1; Table S2; Fig. S2). A further eight associations reached suggestive significance (*P*-value < 1 × 10^-6^; threshold close to the chrX-wide Bonferroni threshold corrected for the number of independent variants (*26*) (0.05/38,231 = 1.3 × 10^-6^)) for six autoimmune diseases: three for AIHypoT and one for each of IBD, PSC, GD, AIHyperT, and SLE (Table 1; Fig. 1; Table S2; Fig. S2). Two loci physically overlapped: one among autoimmune thyroid conditions near *GPR174*/*P2RY10* and one among AIHypoT, RA, and SLE near *IRAK1*/*MECP2*, with evidence suggesting a shared underlying causal variant in both regions (Table S3). Half of the associations (8/16) were observed for AIHypoT, consistent with it providing the highest statistical power (81,718 cases, 732,951 controls, Fig. S3).

**Fig. 1.**
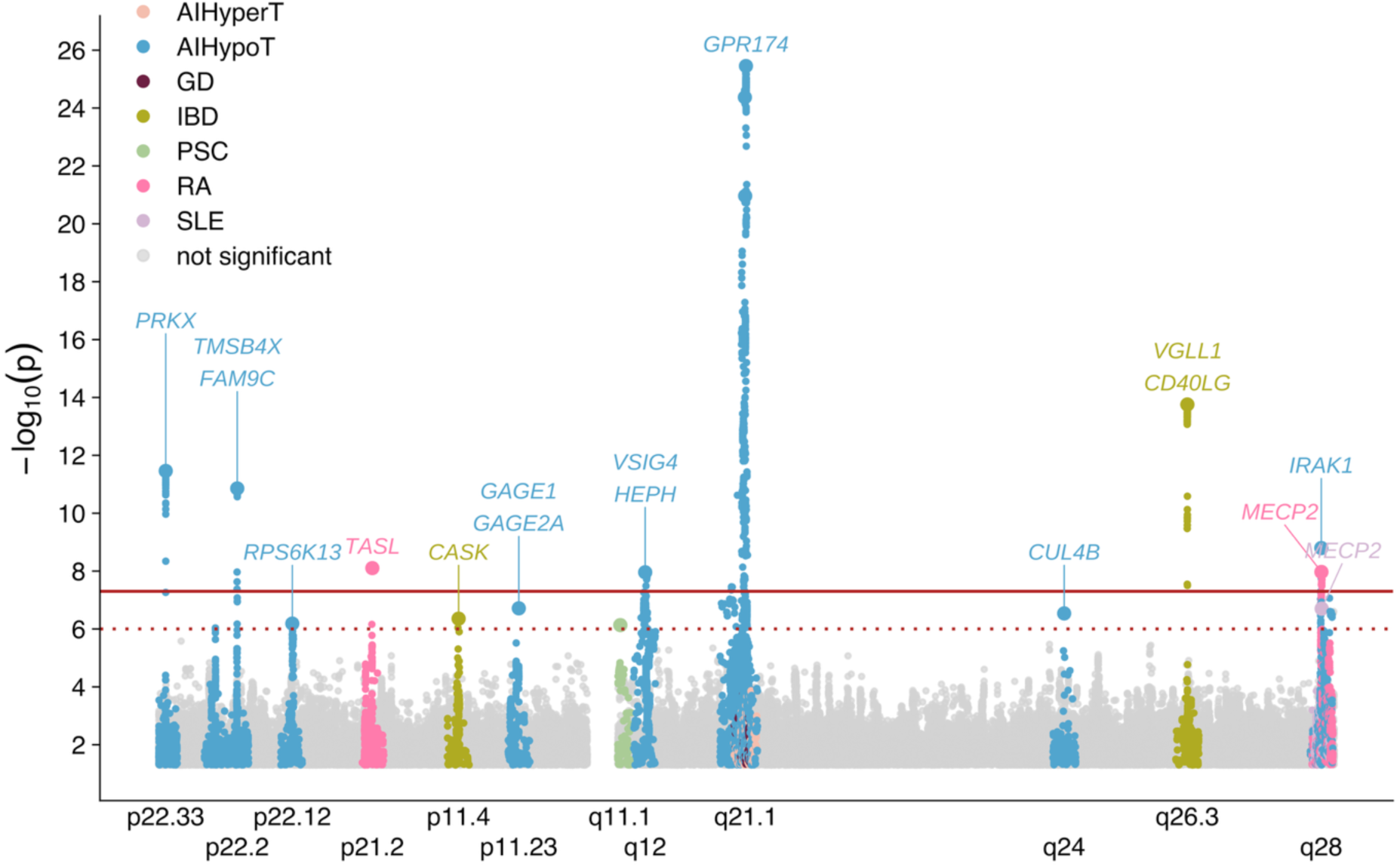
Manhattan plot of meta-analysis *P*-value across 13 autoimmune diseases in chrX. Manhattan plot shows the smallest *P*-value per variant (cross-cohort minor allele frequency (MAF) ≥ 0.01 and imputation INFO score ≥ 0.8) across all 13 phenotypes. The *x*-axis denotes chromosome position with cytoband indicated. The *y*-axis represents -log_10_(*P*-values) of meta-analyses. Colors indicate the autoimmune disease where the association were observed. Horizontal solid and dashed lines indicate the genome-wide significance threshold (5 × 10^-8^) and suggestive significance threshold (1 × 10^-6^), respectively. Each locus is annotated by the nearest gene(s).

**Table 1.**
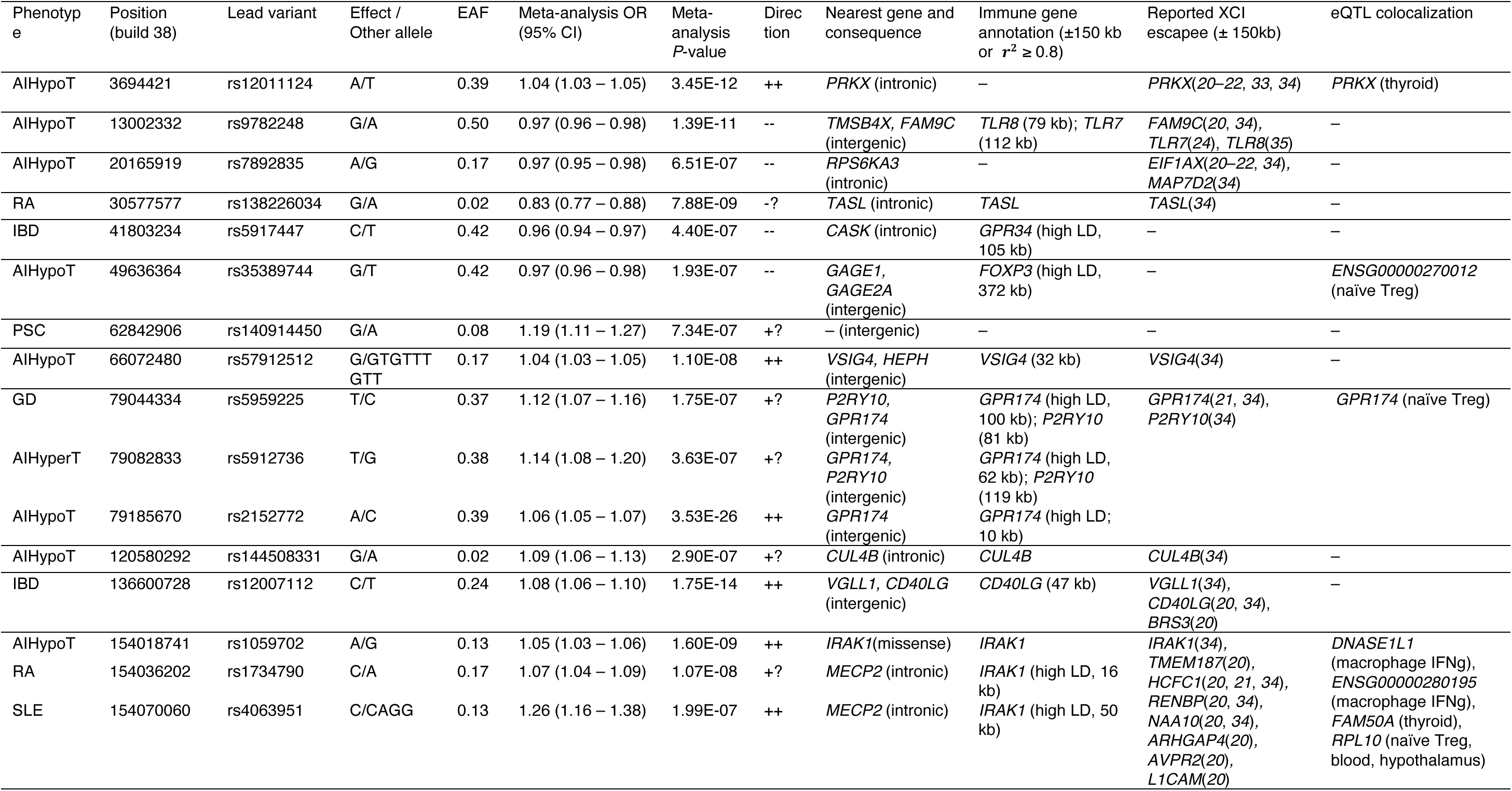
Lead variants for 12 loci below the suggestive significance threshold (*P*-value < 1 × 10^-6^) in the chrX wide association study meta-analysis of autoimmune diseases. For intergenic variants, two nearest protein coding genes within 150 kb of the lead variant are shown. We annotated immune-related gene(*32*) if the lead variant is physically within the gene, or is located within 150 kb of the gene, or in high LD (*r*^2^ ≥ 0.8) with a variant within the gene. We also annotated if there is any reported XCI escapees in the 150 kb window. EAF = effect allele frequency. CI = confidence interval.

| Phenotype | Position (build 38) | Lead variant | Effect / Other allele | EAF | Meta-analysis OR (95% CI) | Meta-analysis *P*-value | Direction | Nearest gene and consequence | Immune gene annotation (±150 kb or ***r***<sup>**2**</sup> ≥ 0.8) | Reported XCI escapee (± 150kb) | eQTL colocalization |
|---|---|---|---|---|---|---|---|---|---|---|---|
| AIHypoT | 3694421 | rs12011124 | A/T | 0.39 | 1.04 (1.03 – 1.05) | 3.45E-12 | ++ | *PRKX* (intronic) | – | *PRKX*(*20–22*, *33*, *34*) | *PRKX* (thyroid) |
| AIHypoT | 13002332 | rs9782248 | G/A | 0.50 | 0.97 (0.96 – 0.98) | 1.39E-11 | -- | *TMSB4X, FAM9C* (intergenic) | *TLR8* (79 kb); *TLR7* (112 kb) | *FAM9C*(*20*, *34*)*, TLR7*(*24*), *TLR8*(*35*) | – |
| AIHypoT | 20165919 | rs7892835 | A/G | 0.17 | 0.97 (0.95 – 0.98) | 6.51E-07 | -- | *RPS6KA3* (intronic) | – | *EIF1AX*(*20–22*, *34*)*, MAP7D2*(*34*) | – |
| RA | 30577577 | rs138226034 | G/A | 0.02 | 0.83 (0.77 – 0.88) | 7.88E-09 | -? | *TASL* (intronic) | *TASL* | *TASL*(*34*) | – |
| IBD | 41803234 | rs5917447 | C/T | 0.42 | 0.96 (0.94 – 0.97) | 4.40E-07 | -- | *CASK* (intronic) | *GPR34* (high LD, 105 kb) | – | – |
| AIHypoT | 49636364 | rs35389744 | G/T | 0.42 | 0.97 (0.96 – 0.98) | 1.93E-07 | -- | *GAGE1, GAGE2A* (intergenic) | *FOXP3* (high LD, 372 kb) | – | *ENSG00000270012* (naïve Treg) |
| PSC | 62842906 | rs140914450 | G/A | 0.08 | 1.19 (1.11 – 1.27) | 7.34E-07 | +? | – (intergenic) | – | – | – |
| AIHypoT | 66072480 | rs57912512 | G/GTGTTTGTT | 0.17 | 1.04 (1.03 – 1.05) | 1.10E-08 | ++ | *VSIG4, HEPH* (intergenic) | *VSIG4* (32 kb) | *VSIG4*(*34*) | – |
| GD | 79044334 | rs5959225 | T/C | 0.37 | 1.12 (1.07 – 1.16) | 1.75E-07 | +? | *P2RY10, GPR174* (intergenic) | *GPR174* (high LD, 100 kb); *P2RY10* (81 kb) | *GPR174*(*21*, *34*), *P2RY10*(*34*) | *GPR174* (naïve Treg) |
| AIHyperT | 79082833 | rs5912736 | T/G | 0.38 | 1.14 (1.08 – 1.20) | 3.63E-07 | +? | *GPR174, P2RY10* (intergenic) | *GPR174* (high LD, 62 kb); *P2RY10* (119 kb) |  |  |
| AIHypoT | 79185670 | rs2152772 | A/C | 0.39 | 1.06 (1.05 – 1.07) | 3.53E-26 | ++ | *GPR174* (intergenic) | *GPR174* (high LD; 10 kb) |  |  |
| AIHypoT | 120580292 | rs144508331 | G/A | 0.02 | 1.09 (1.06 – 1.13) | 2.90E-07 | +? | *CUL4B* (intronic) | *CUL4B* | *CUL4B*(*34*) | – |
| IBD | 136600728 | rs12007112 | C/T | 0.24 | 1.08 (1.06 – 1.10) | 1.75E-14 | ++ | *VGLL1, CD40LG* (intergenic) | *CD40LG* (47 kb) | *VGLL1*(*34*)*, CD40LG*(*20*, *34*), *BRS3*(*20*) | – |
| AIHypoT | 154018741 | rs1059702 | A/G | 0.13 | 1.05 (1.03 – 1.06) | 1.60E-09 | ++ | *IRAK1*(missense) | *IRAK1* | *IRAK1*(*34*)*, TMEM187*(*20*)*, HCFC1*(*20*, *21*, *34*)*, RENBP*(*20*, *34*)*, NAA10*(*20*, *34*)*, ARHGAP4*(*20*)*, AVPR2*(*20*)*, L1CAM*(*20*) | *DNASE1L1* (macrophage IFNg), *ENSG00000280195* (macrophage IFNg), *FAM50A* (thyroid), *RPL10* (naïve Treg, blood, hypothalamus) |
| RA | 154036202 | rs1734790 | C/A | 0.17 | 1.07 (1.04 – 1.09) | 1.07E-08 | +? | *MECP2* (intronic) | *IRAK1* (high LD, 16 kb) |  |  |
| SLE | 154070060 | rs4063951 | C/CAGG | 0.13 | 1.26 (1.16 – 1.38) | 1.99E-07 | ++ | *MECP2* (intronic) | *IRAK1* (high LD, 50 kb) |  |  |

Eight of the 12 loci mapped within or near immune-relevant genes (Table 1), including genes involved in Toll-like receptor (TLR) signaling pathway (*TLR7*/*TLR8*, *TASL*, *IRAK1*), immune regulation (*FOXP3*, *VSIG4*, *CD40LG*), and LysoPS G-protein coupled receptors with potential roles in immunity(*27–30*) (*GPR34*, *GPR174*, *P2RY10*). Collectively, these findings demonstrate a role of common variation in chrX immune genes in autoimmunity susceptibility.

While earlier GWAS(*8–16*), including a recent AIHypoT meta-analysis of FinnGen and UKB(*14*), have found support for most of these loci in one or more autoimmune diseases, our analyses both expand the associated diseases profile of a known autoimmune locus and identify a novel disease association. The *TASL* locus has previously been associated with SLE(*8*, *9*); here, we identified an RA association in the locus led by a low-frequency intronic variant rs138226034-G (OR = 0.83 [0.77 – 0.88], *P*-value = 7.88 × 10^-9^). rs138226034-G is enriched in Finland (allele frequency (AF) = 0.023 in FinnGen and 0.013 in UKB; 1.9-times more frequent in Finnish than in non-Finnish Europeans(*31*)), and is in impartial LD with the previously reported SLE-protective variant rs887369-A (*r* = 0.27 in the Finnish population), which did not reach significance in our analyses of RA or SLE. In the *CASK* locus, we identify rs5917447-C (AF = 0.42) associated with IBD at the suggestive significance level (OR = 0.96 [0.94 – 0.97], *P*-value = 4.40 × 10^-7^). The variant is in intron 2 of *CASK*, a gene encoding for a protein relevant to brain development, and near *GPR34*, a gene encoding for a LysoPS G-protein coupled receptor and is nested with intron 5 of *CASK*.

### Fine-mapping finds potential causal variants

To identify potential causal variants at these loci, we conducted fine-mapping for all 16 associations reaching suggestive threshold (*P*-value < 1 × 10^-6^) using SuSiE(*36*). Fine-mapping identified 16 good quality credible sets for 15 associations: one credible set per association, except the *IRAK1*-AIHypoT association yielding two credible sets, and the *CASK/GPR34*-IBD association having no good quality credible set (Table S4). For most good quality credible sets (56%), the lead variant also had the highest posterior inclusion probability (PIP). In the credible sets, we found three missense variants, rs3827440 in *GPR174* for the three autoimmune thyroid conditions (PIP = 0.003 – 0.02) and two variants in high LD (*r* = 0.98) in *IRAK1* for RA and SLE (rs1059702, PIP = 0.02 and 0.03, respectively; rs1059703, PIP = 0.008 and 0.009, respectively) (Table S5).

Among the associations, the *TASL* locus showed the highest fine-mapping resolution with the credible set containing only the Finnish-enriched lead variant (rs138226034, PIP = 0.95). To further disentangle the effects of the Finnish-enriched rs138226034 and the previously reported SLE-associated rs887369 on RA at the *TASL* locus, we grouped individuals based on genotypes of the two variants. Six groups were defined according to the number of protective alleles, rs887369-A and rs138226034-G, and the low-frequency rs138226034-G always co-occurred with the more common rs887369-A. Rs887369-A alone showed limited protective effect (1|0: OR = 0.96, *P*-value = 0.058; 2|0: OR = 0.95, *P*-value = 0.055; Fig. 2; Table S7), while rs138226034-G on top of rs887369-A showed substantially larger protective effects (1|1: OR = 0.77, *P*-value = 3.50 × 10^-5^; Fig. 2; Table S7) and the difference was significant (1|1 versus 1|0 *P*-value = 0.001, two-sided z-test). The strongest protection from RA was observed in individuals homozygous for both variants (2|2: OR = 0.66 [0.53 – 0.83], *P*-value = 3.3 × 10^-4^). Sex-specific analyses showed consistent pattern (Figs. S4 and S5; Table S7).

**Fig. 2.**
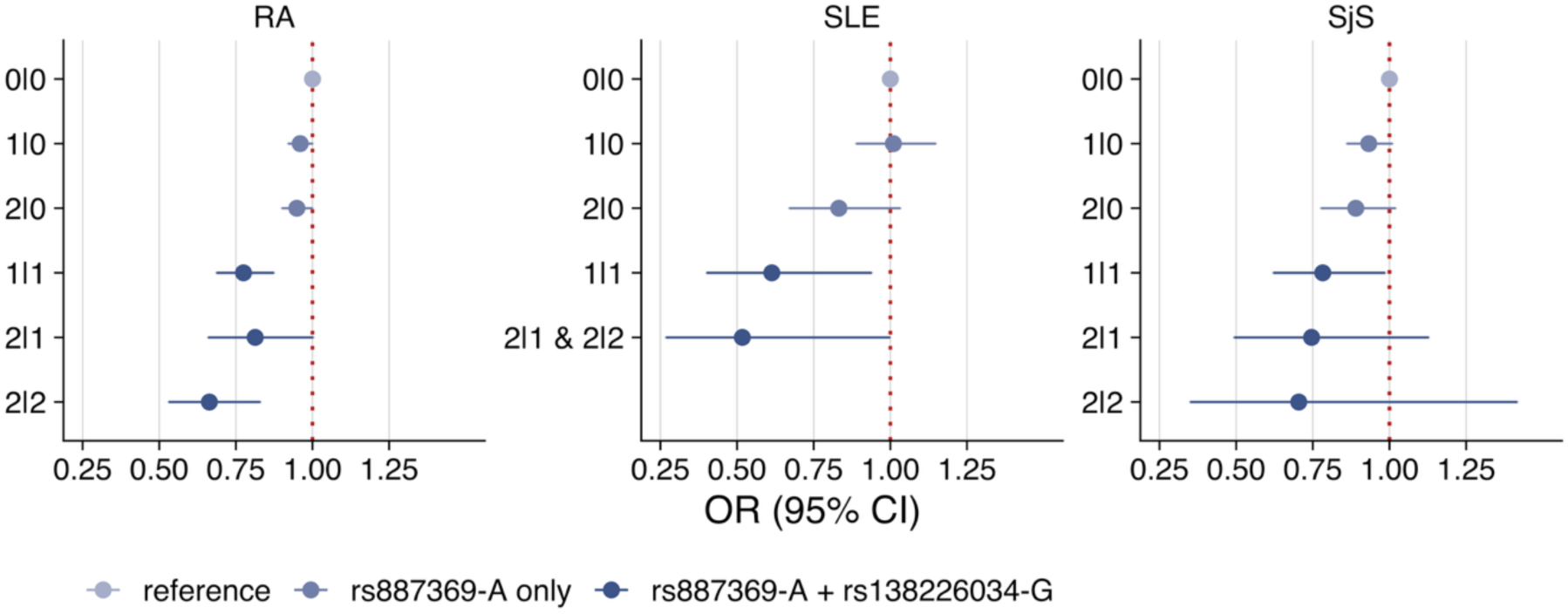
Associations of combined rs887369 and rs138226034 genotypes at the *TASL* locus with RA, SLE and SjS. ORs and 95% CIs are shown for genotype groups, with the first and second digits indicating the number of rs887369-A and rs138226034-G alleles, respectively. The OR for the genotype combinations were calculated using logistic regression including age, sex, genotyping batches and the first ten genetic principal components as covariates, with 0|0 group as the reference group. Numeric results are reported in Table S7.

### Colocalization pinpoints candidate effector genes and mechanisms

As the associated loci could alter disease susceptibility via gene expression, we evaluated colocalization between the autoimmune associations from the meta-analysis and expression datasets available in eQTL catalogue^35^. We focused on genes expressed in disease relevant tissues (Materials and methods). We observed eQTL colocalization (good quality credible sets, PP(H4) > 70% and CLPA > 0.1) for five associations – *PRKX*-AIHypoT, *GAGE1*/*GAGE2*-AIHypoT, *GPR174*-AIHypoT, *GPR174*/*P2RY10*-AIHyperT, *IRAK1*-AIHypoT (Table 1; Table S6). In two loci the results pointed to a single gene-tissue or cell type pair. The AIHypoT association at the *PRKX* locus colocalized with the expression of *PRKX* specifically in the thyroid (PP(H4) = 0.97). The eQTL lead variant in the GTEx thyroid, rs11152544-T, is in high LD with the AIHypoT lead variant rs12011124-A (*r* = 0.98) and associated with a decreased expression of *PRKX* (*β* =-0.45, SE = 0.034, *P*-value = 3.87 × 10^-33^) and an increased susceptibility of AIHypoT (OR = 1.04 [1.03 – 1.05], *P*-value = 8.56 × 10^-12^). In the *GPR174*/*P2RY10* locus, the associations for both AIHypoT and AIHyperT colocalized with the *GPR174* eQTL in naïve regulatory T cells, proposing *GPR174* as the effector gene; the GD association in the locus showed suggestive evidence of colocalization with the same eQTL (PP(H4) = 0.68). The eQTL lead variant, rs143442672-A, is located 21kb upstream of *GPR174* and in LD with the GWAS lead variants for AIHypoT, AIHyperT and GD (*r*^2^ > 0.5). Rs143442672-A associated with an increased expression of *GPR174* (*β* = 0.47, SE = 0.087, *P*-value = 5.17 × 10^-7^) and an increased susceptibility of all three autoimmune thyroid conditions (AIHypoT: OR = 1.04 [1.03 – 1.05], *P*-value = 1.56 × 10^-17^; GD: OR = 1.08 [1.04 – 1.13], *P*-value = 1.45 × 10^-4^; AIHyperT: OR = 1.11 [1.06 – 1.17], *P*-value = 3.12 × 10^-5^). We also examined colocalization results from single-cell multiome study of peripheral blood mononuclear cells (PBMCs) for genome-wide significant associations in FinnGen R12 (*38*) (Table S6). While the *PRKX* and *GPR174* eQTL colocalizations were not observed in these data, we found strong evidence for colocalization at the *TASL* locus, where the RA association colocalized with caQTL signals at a peak (chrX: 30577608-30578107) at the *TASL* promoter in PBMCs, CD4+ and CD8+ T cells, and CD4+ central memory T cells (all PP(H4) = 1.00, CLPA ≥ 0.98). The RA protective variant rs138226034-G was associated with reduced chromatin accessibility. This peak was further linked to the expression of *TASL*, *GK*, *TAB3*, with the strongest peak-to-gene link observed for *TASL* in PBMCs.

To further elaborate the underlying mechinisms, we examinerd colocalization between disease associations and laboratory measurements, identifying evidence of colocalization for five associations (Table S6), of which we highlight two below. At the *PRKX* locus, thyroid-stimulating hormone (TSH) measurement coincided with the AIHypoT association (PP(H4) = 0.92) with the lead variant rs12011124-A associated with increased levels of TSH, aligning with the risk-increasing effect on AIHypoT. At the *IRAK1*/*MECP2* locus, the RA and SLE associations colocalized with erythrocyte sedimentation rate (ESR), a non-specific measure of inflammation used for monitoring autoimmune conditions(*39*) (PP(H4) = 0.95 and 0.90, respectively). The disease risk-increasing alleles associated with increased ESR (rs1734790-C: *β* = 0.013, SE = 0.0027, *P*-value = 1.23 × 10^-6^; rs4063951-C: *β* = 0.016, SE = 0.0030, *P*-value = 1.05 × 10^-7^). In addition, in the locus AIHypoT and ESR shared the same lead missense variant (rs1059702-A) with the disease risk increasing allele associated with increased ESR (*β* = 0.021, SE = 0.0029, *P*-value = 4.61 × 10^-13^), providing further evidence for *IRAK1* as the functional candidate gene for this association.

### Associated loci show shared and disease-specific effects

Since shared genetic effects are common among autoimmune diseases(*6*, *40*, *41*), we assessed whether the identified chrX lead variants also share effects among autoimmune diseases (Fig. 3A). Distinct patterns of pleiotropy emerged across loci. At the *IRAK1* locus, rs1059702-A conferred increased risk across all autoimmune diseases, evidenced by directionally consistent effects across all 13 diseases and associations with nominal significance (*P*-value < 0.01) for four diseases (AIHypoT, RA, SLE, CD). Such a pattern is consistent with the broadly acting immune-modulatory role for *IRAK1*(*42*). At the *TASL* locus, rs138226034-G was associated with reduced risk for the three systemic autoimmune rheumatic diseases, with effect magnitudes among the largest ones observed across the identified loci (RA: OR = 0.83 [0.77 – 0.88], *P*-value = 7.88 × 10^-9^; SjS: OR = 0.80 [0.69 – 0.92], *P*-value = 0.0017; SLE: OR = 0.62 [0.48 – 0.80], *P*-value = 0.0024). Similarly to RA, the protective effect in SLE and SjS observed here appears to be largely driven by the fine-mapped Finnish-enriched variant rs138226034-G (Fig. 2; Table S7). Conversely, the *GPR174*/*P2RY10* locus showed a more heterogenous pattern: rs2152772-A increased risk for autoimmune thyroid diseases and T1D but decreased risk for IBD and psoriasis (*P*-values ≤ 0.008). Further, several lead variants showed no additional nominal significant association (*P*-value ≥ 0.01) with any of the other 12 autoimmune diseases, including *CASK/GPR34* and *VGLL1*/*CD40LG* loci for IBD, *PRKX, GAGE1/GAGE2, CUL4B* and *VSIG4*/*HEPH* loci for AIHypoT, suggesting more constrained roles for these variants in autoimmune susceptibility.

**Fig. 3.**
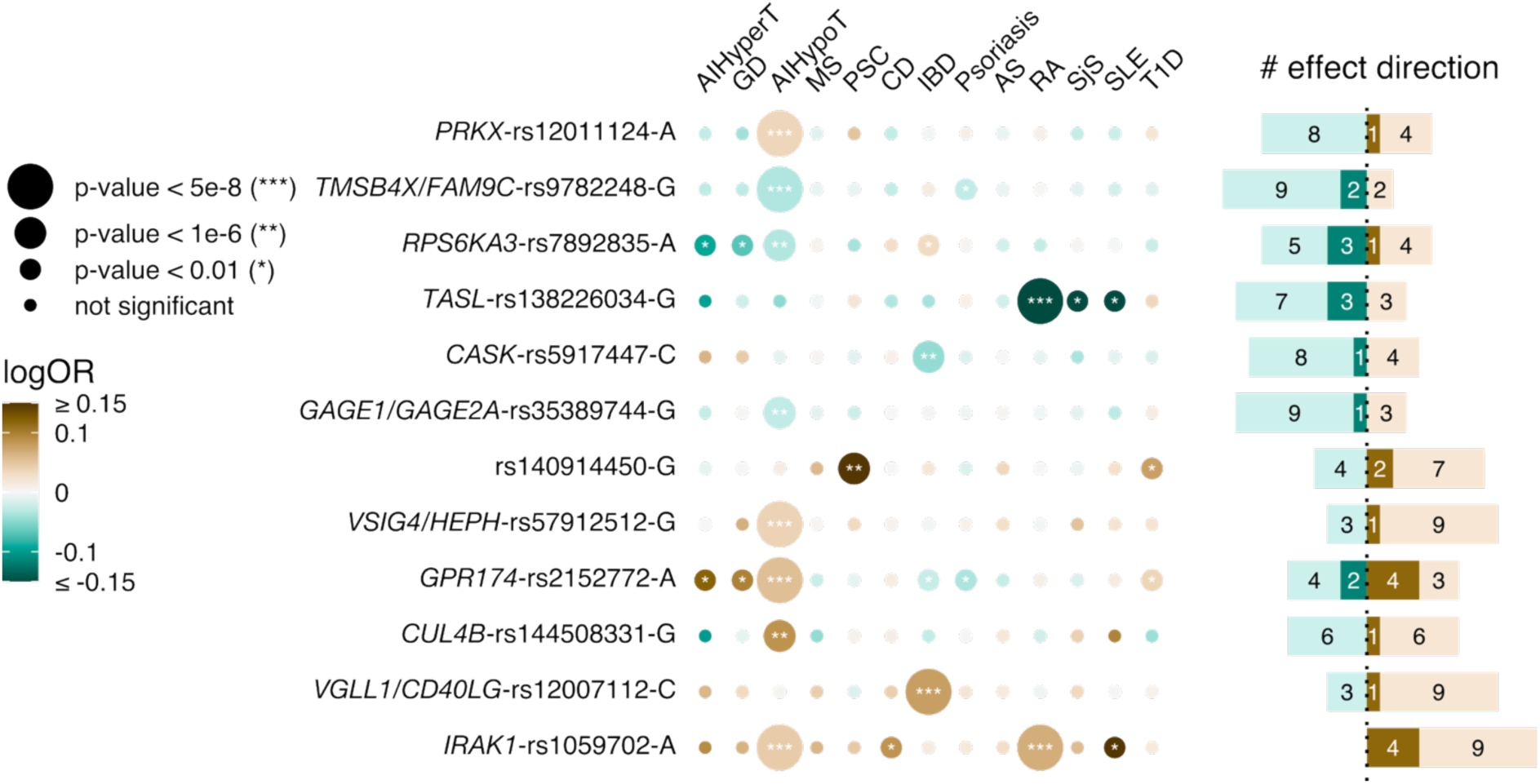
Comparison of loci across autoimmune diseases. The left panel shows estimated effect sizes of lead variants’ minor alleles on each autoimmune disease. The color of each dot indicates the direction and magnitude of the effect size. The size of each dot indicates significance of the association. The right panel shows the distribution of effect directions across autoimmune diseases. Dark shaded bars indicate associations reaching nominal significance (*P*-value < 0.01) and light shade bar indicate the nonsignificant associations. For loci with overlapping association across phenotypes (the *GPR174*/*P2RY10* and *IRAK1*/*MECPE2* loci), the variant with the most significant association was included.

AIHypoT, GD and AIHyperT share aspects of their autoimmune aetiology, but AIHypoT is typically characterized by reduced thyroid hormone levels, in contrast to elevated levels in GD and AIHyperT(*14*, *43*). We therefore applied linemodels(*44*) to estimate whether the eight AIHypoT lead variants have shared or opposite effects on GD and AIHyperT relative to AIHypoT. With a posterior probability threshold at 0.8, we identified most loci (5/8 for GD and 3/8 for AIHyperT; Fig. S6) were categorized as having shared effects, including the *GPR174*/*P2RY10* locus, recently also linked with Hashimoto’s thyroiditis(*13*). This pattern is consistent with previous analyses of AIHypoT and GD spanning both autosomal and chrX loci(*14*) and suggests AIHypoT loci may primarily contribute to the autoimmune component common to thyroid diseases rather than to divergent thyroid hormone outcomes. In contrast, the *PRKX* locus, showed an opposite effect for AIHypoT compared to GD and AIHyperT (Fig. S6). This finding aligns with the AIHypoT-specific association at the locus and proposes the *PRKX* locus may encompass a distinct biological mechanism to the other thyroid disease loci.

### Multivariate analysis identifies additional chrX associations

We next performed a multivariate association analysis for autoimmune diseases exploiting their shared genetic basis to boost power to identify associations. We first estimated the pairwise genetic correlations across the 13 autoimmune diseases for the non-HLA autosomal genome and identified a major cluster of genetically correlated autoimmune disorders (CD, RA, SjS, SLE, PSC, AIHyperT, GD, AIHypoT, T1D; Fig. S8). We then applied MTAG(*45*) to the meta-analyzed summary statistics of these nine diseases. This yields GWAS equivalent effective sample sizes ranging from 20,012 for CD to 161,827 for AIHypoT (Table S9).

MTAG identified ten additional genome-wide significant associations across six loci (*P*-value < 5 × 10^-8^; Table 2). At the *GPR174/P2RY10* and *IRAK1/MECP2* loci, associations that were suggestive in the univariate analyses reached genome-wide significance (*GPR174/P2RY10* for AIHyperT, *IRAK1/MECP2* for SLE), while additional disease associations were also identified (*GPR174/P2RY10* for T1D; *IRAK1/MECP2* for CD, AIHyperT and SjS), mirroring the broad cross-disease effects observed at these two loci.

**Table 2.** Lead variants for nine loci reaching the genome-wide significance threshold (*P*-value < 5 × 10^-8^) in the MTAG analysis of nine autoimmune diseases. Associations reaching the genome-wide significance threshold only in MTAG are underscored. For intergenic variants, two nearest protein coding genes within 150 kb of the lead variant are shown. We further annotated if the lead variant is physically within a previously reported XCI escapee or near an escapee in the 150 kb window. EAF = effect allele frequency. CI = confidence interval.

| Phenotype | Position (build 38) | Lead variant | Effect / Other allele | EAF | MTAG OR (95% CI) | MTAG *P*-value | Meta-analysis OR (95% CI) | Meta-analysis *P*-value | Nearest gene and consequence | Reported XCI escapee (± 150kb) |
|---|---|---|---|---|---|---|---|---|---|---|
| AIHypoT | 3694161 | rs7892046 | C/T | 0.39 | 1.02 (1.02—1.03) | 1.99E-11 | 1.04 (1.02—1.06) | 4.10E-12 | *PRKX* (intronic) | *PRKX*(*20–22*, *33*, *34*) |
| AIHypoT | 13002332 | rs9782248 | G/A | 0.50 | 0.98 (0.97—0.98) | 1.21E-11 | 0.97 (0.96—0.98) | 1.39E-11 | *TMSB4X, FAM9C* (intergenic) | *FAM9C*(*20*, *34*)*, TLR7*(*24*), *TLR8*(*35*) |
| CD | 21831241 | rs142371700 | C/T | 0.12 | 1.07 (1.05—1.10) | 1.26E-08 | 1.09 (1.04—1.13) | 1.01E-04 | *MBTPS2, YY2* (intergenic) [*ENSG00000304431* (intronic)] | – |
| CD | 25697836 | rs10521936 | G/A | 0.07 | 1.09 (1.06—1.12) | 1.16E-08 | 1.11 (1.06—1.17) | 4.34E-05 | – | – |
| CD | 41396365 | rs139896351 | A/G | 0.02 | 0.86 (0.82—0.91) | 1.58E-08 | 0.80 (0.72—0.89) | 5.57E-05 | *DDX3X, NYX* (intergenic) | *DDX3X*(*20*, *22*, *33*, *34*) |
| AIHypoT | 66295723 | rs149242479 | T/C | 0.11 | 1.03 (1.02—1.04) | 1.33E-08 | 1.05 (1.03—1.06) | 1.66E-08 | *HEPH* (intergenic) | – |
| AIHyperT | 79002609 | rs5912203 | T/C | 0.37 | 1.04 (1.03—1.05) | 5.20E-10 | 1.14 (1.08—1.20) | 3.84E-07 | *P2RY10, GPR174* (intergenic) | *GPR174*(*21*, *34*), *P2RY10*(*34*)*, ITM2A*(*20*) |
| AIHypoT | 79185670 | rs2152772 | A/C | 0.39 | 1.04 (1.03—1.05) | 3.42E-28 | 1.06 (1.05—1.07) | 3.53E-26 | *GPR174* (intergenic) |  |
| T1D | 79216691 | rs5912820 | G/A | 0.17 | 0.93 (0.91—0.96) | 2.72E-08 | 0.93 (0.90—0.97) | 1.18E-04 | *GPR174, ITM2A* (intergenic) |  |
| CD | 131715004 | rs62616479 | A/G | 0.26 | 1.06 (1.04—1.08) | 2.91E-10 | 1.07 (1.04—1.11) | 4.10E-06 | *IGSF1* (intergenic) [*FIRRE* (intronic)] | *FIRRE*(*34*, *46*) |
| CD | 154012056 | rs731642 | A/G | 0.17 | 1.08 (1.06—1.10) | 4.18E-13 | 1.09 (1.05—1.13) | 1.56E-06 | *IRAK1* (intronic) | *IRAK1*(*34*)*, TMEM187*(*20*)*, HCFC1*(*20*, *21*, *34*)*, RENBP*(*20*, *34*)*, NAA10*(*20*, *34*)*, ARHGAP4*(*20*)*, AVPR2*(*20*)*, L1CAM*(*20*) |
| AIHyperT | 154018741 | rs1059702 | A/G | 0.13 | 1.06 (1.04—1.08) | 1.37E-10 | 1.10 (1.02—1.18) | 1.24E-02 | *IRAK1* (missense) |  |
| AIHypoT | 154018741 | rs1059702 | A/G | 0.13 | 1.04 (1.03—1.05) | 2.88E-12 | 1.05 (1.03—1.06) | 1.60E-09 | *IRAK1* (missense) |  |
| SLE | 154018741 | rs1059702 | A/G | 0.13 | 1.06 (1.04—1.08) | 2.49E-10 | 1.23 (1.13—1.35) | 2.07E-06 | *IRAK1* (missense) |  |
| SjS | 154031941 | rs2075596 | A/G | 0.12 | 1.06 (1.04—1.08) | 6.16E-09 | 1.06 (1.00—1.13) | 4.46E-02 | *MECP2* (intronic) |  |
| RA | 154112904 | rs5987212 | T/C | 0.14 | 1.05 (1.03—1.07) | 3.75E-08 | 1.07 (1.05—1.10) | 1.21E-08 | *MECP2* (intronic) |  |

The largest gain in association discovery was observed for CD, for which no loci reached suggestive significance in the univariate meta-analysis (*P*-value ≥ 1.56 × 10^-6^). MTAG identified four novel genome-wide significant common variant associations at loci near or within *MBTPS2*/*YY2*, *DDX3X*/*NYX*, *FIRRE/IGSF1*, and an intergenic locus in Xq21.3. All four showed concordant effects in univariate meta-analysis with 4.10 × 10^-6^ ≤ *P*-value ≤ 1.10 × 10^-4^. Among these loci, the strongest signal was observed at the *FIRRE/IGSF1* locus. The lead variant rs62616479 is in intron 11 of *FIRRE*, a *trans*-acting long non-coding RNA, with an established role in the maintenance of inactive X structure(*46–48*), and a potential involvement immune regulation following findings from *in vivo* experiment that showed *Firre* overexpression leads to increased level of pro-inflammatory cytokines upon stimulation in mice(*48*). In MTAG, rs62616479-A was associated with increased CD risk (OR = 1.06 [1.04 – 1.08], *P*-value = 2.91 × 10^-10^), with a concordant effect estimated in the univariate meta-analysis (OR = 1.07 [1.04 – 1-11], *P*-value = 4.10 × 10^-6^). Across the 13 autoimmune diseases, the effects at this locus were largely CD-specific (Fig. S9).

### Autoimmune loci display links to XCI escape

Up to 25% of genes in chrX escape from XCI with expression from both the active and inactive X, which is often reflected as higher gene expression levels in females(*21*, *22*, *33*, *49*). XCI escape has therefore been proposed to contribute to the female bias observed in autoimmune diseases. To assess potential role of XCI escape in our study, we identified genes in each associated locus (±150 kb around lead variant) and annotated those ever reported to escape XCI based on studies that had directly evaluated the presence of inactive X (Xi) expression (*20*, *21*, *33*, *34*, *50*). Integrating loci from uni- and multivariate analyses, 10 of the 16 loci mapped to or near previously nominated escapees(*20–22*, *33*, *34*) (Tables 1 and 2), including several immune-related genes such as *TLR7*/*TLR8*, *TASL*, *VSIG4*, *CD40LG*, and *IRAK1*. These annotated escapees included both constitutive escapees (*PRKX*, *DDX3X*) and those with more context-dependent escape patterns (e.g. *GPR174*, *TLR7*(*24*)).

We next assessed whether these annotated escapees show evidence for female-biased expression in relevant tissue and immune cell types(*21*, *33*, *50*). At five of the ten loci (*PRKX*, *TASL*, *DDX3X/NYX, GPR174/P2RY10, VGLL1/CD40LG*), at least one annotated escapee showed significant female-biased expression in at least one selected tissue or immune cell type, with *PRKX* showing the broadest female-biased expression pattern in 15 tissues and cell types (Fig. S10). In the two instances where colocalization evidence pointed to plausible effector gene-tissue pairs, namely the *PRKX* locus in the thyroid and the *GPR174*/*P2RY10* locus in CD4+ naïve regulatory T cells, the candidate genes, *PRKX* and *GPR174*, showed female-biased expression in the corresponding tissue or cell type (Fig. S10). For *PRKX* there is additionally direct evidence for Xi expression in the thyroid, with the Xi adding a further 25-54% of expression in two female samples with available data(*51*) (Fig. 4A), matching to the 1.45-fold greater female expression in the thyroid(*21*) (Fig. 4B). For *GRP174*, the evidence is less established. Although the gene has been documented to show Xi expression in female lymphoblast cell line(*34*) and immune cells using three female samples(*33*), no Xi expression was detected in CD4+ naïve regulatory T cells across seven female samples(*33*). Nevertheless, this convergence of genetic and expression evidence nominates disease-relevant gene-tissue contexts for two XCI escapees and suggests that their female-biased expression, plausibly resulting from Xi expression, may contribute to autoimmune disease risk.

**Fig. 4.**
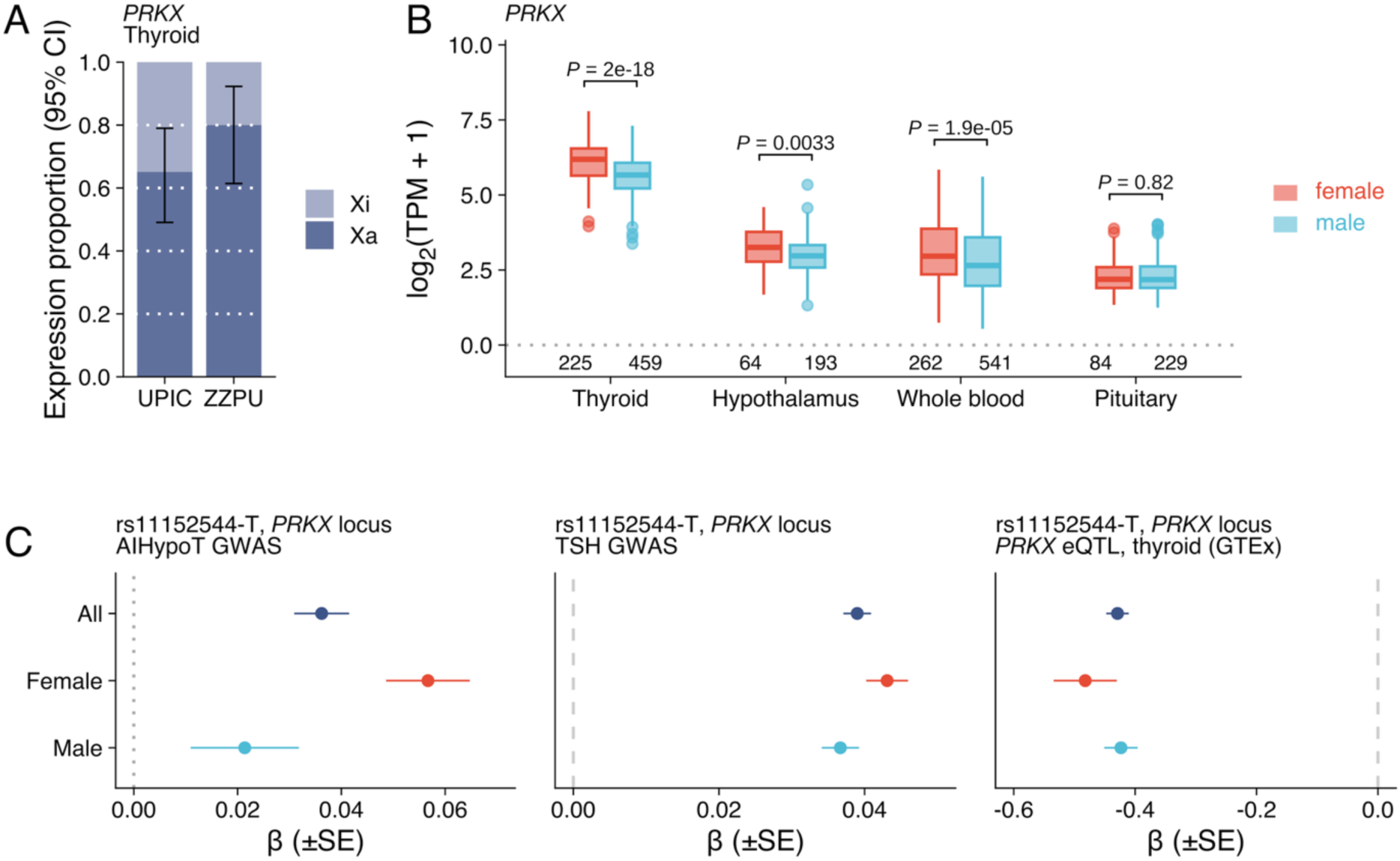
XCI pattern and sex-specific gene expression of *PRKX*, and sex-specific genetic effects at the *PRKX* locus. **(A)** XCI pattern of *PRKX* in two GTEx female donors (sample ID shown on the x-axis) with completely skewed XCI, i.e., the same chrX is inactivated in nearly all cells, allowing assessment of Xi expression (data from (*51*)). **(B)** Sex-specifc gene expression of *PRKX* (y-axis) in AIHypoT related tissues (x-axis) in GTEx v11. Expression values are shown as Transcripts Per Million (TPM). Two-sided Wilcoxon rank-sum test was used for significance testing gene expression between sexes. Samples sizes were indicated at the bottom. **(C)** Effect sizes of rs11152544-T at the *PRKX* locus for AIHypoT, TSH, and *PRKX* expression in thyroid.

Assuming genetic variation affects expression from the active and inactive X similarly, variants regulating XCI escape genes would be expected to have larger effects on total gene expression levels in females than in males, potentially resulting in female-biased disease associations. We therefore compared sex-specific genetic effects at associated loci. Four loci showed female-biased patterns in genetic effects (sex-difference *Z* score < 0; *PRKX*, *TASL*, *VSIG4/HEPH*, *VGLL1*/*CD4LG* loci), with *PRKX* being the only locus showing a statistically significant sex difference (Fig. 4C).

At the *PRKX* locus, we observed directionally concordant female-biased pattern across different layers of regulation. The AIHypoT lead variant rs12011124 is in high LD with the thyroid *PRKX* eQTL lead variant rs11152544 (*r* = 0.98). Both variants showed significant female-biased genetic effect on AIHypoT risk (sex difference *P*-value = 0.0051 and 0.0074 for rs12011124 and rs11152544, respectively; Figs. 4C and S11). A weaker female biased pattern were observed for TSH at both variants (sex difference *P*-value = 0.11 and 0.095 for rs12011124 and rs11152544, respectively; Fig. 4C and S11) and for *PRKX* expression in the thyroid at rs11152544 (sex difference *P*-value = 0.32; Fig. 4C)(*23*). In contrast, at the *GPR174*/*P2RY10* locus, where the likely effector gene *GPR174* is similarly an XCI escapee, although with more variable evidence across tissues and individuals, the AIHypoT association showed similar effects in females and males (female: OR = 1.04 [1.03 – 1.06], *P*-value = 4.16 × 10⁻^8^; male: OR = 1.05 [1.03 – 1.07], *P*-value = 2.86 × 10⁻^6^, and no sex-differential eQTL effect has been reported in CD4+ naïve regulatory T cells.

### Quantification of chrX heritability for autoimmune diseases

Finally, to more broadly quantify the role of X-chromosomal variation in autoimmune disease susceptibility and sex differences, we estimated the proportion of additive variance in each of the 13 autoimmune diseases accountable to the variants with MAF > 0.01 in chrX (*h^2^_X_*) and in the autosomes outside the human leukocyte antigen (HLA) region (*h^2^_A_*) using linkage disequilibrium score regression (LDSC)(*52*) in the FinnGen samples (Materials and methods).

In the overall population, *h^2^_X_* were estimated to be significant (*P*-value < 0.05) for T1D, AIHypoT, and RA (Table S12). The highest estimate for *h^2^_X_* was observed for T1D (0.92%, *P*-value = 3.52 × 10⁻^7^), however *h^2^_A_* was not significantly different from zero (23.8%, *P*-value = 0.08). For other diseases, *h^2^_X_* estimates did not reach statistical significance, likely a result of limited sample size (Fig. 5A) and lower trait heritability.

**Fig. 5.**
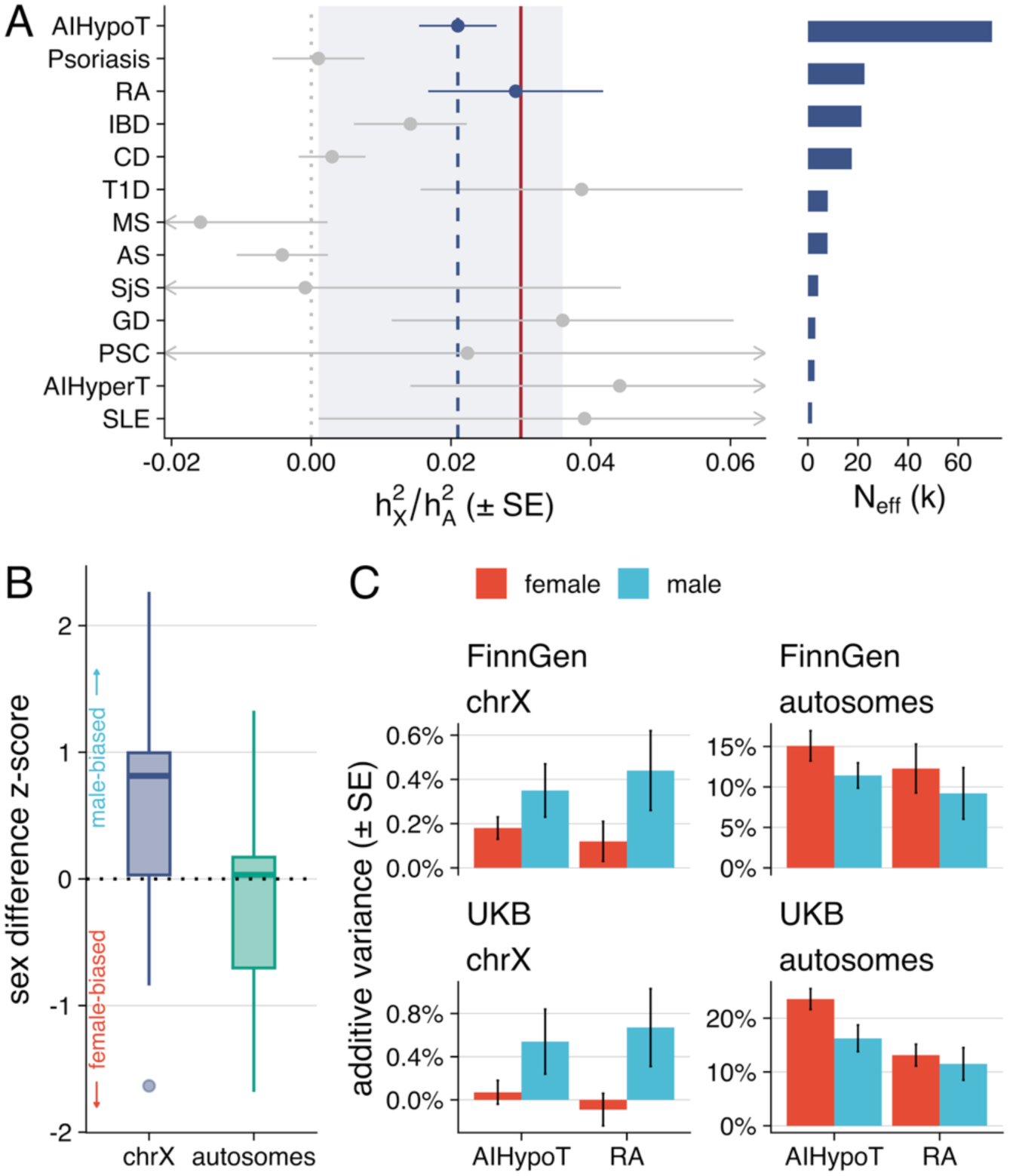
The comparison of chrX and autosomal heritability across autoimmune diseases. **(A)** Left panel shows the ratio of estimated ℎ^2^ in chrX (*h^2^_X_*) to non-HLA autosomal genome (*h^2^_A_*) for each autoimmune disease in the overall FinnGen population. Diseases with nonzero estimates in both chrX and autosomes were highlighted with purple color. The solid line indicates the expected ratio of *h^2^_X_* to *h^2^_A_*, and the dashed line indicates the observed median ratio across 13 autoimmune diseases. Right panel shows the effective sample sizes of each autoimmune disease. **(B)** Sex difference ℎ^2^ z-score of autosomes and chrX. **(C)** Sex-specific estimates of *h^2^_X_* and *h^2^_A_* for AIHypoT and RA in FinnGen (upper) and in UKB (lower). Numeric results are reported in Table S12.

In our previous study of quantitative traits, we observed that chrX contributed to trait heritability at approximately 3% of the autosomal contribution, in line with the proportion of common genetic variants in chrX compared to autosomes(*26*). To examine whether a similar relative contribution is observed for autoimmune diseases, we compared the additive variance attributable to chrX and autosomes (*h^2^_X_*/*h^2^_A_*). Across all 13 autoimmune diseases, the median ratio of *h^2^_X_*/*h^2^_A_* is 0.021 (95% CI: 0.0010 – 0.036) (Fig. 5A). In AIHypoT and RA, the two endpoints, which showed both non-zero *h^2^_X_* and *h^2^_A_*, estimated *h^2^_X_*/*h^2^_A_* is 0.021 (SE = 0.0056) and 0.029 (SE = 0.013), respectively.

We further estimated *h^2^_X_* and *h^2^_A_* separately in females and males (Table S12) to assess the sex-specific contributions of the chrX variation to autoimmune diseases. Despite the female predominance of many autoimmune diseases, chrX heritability is generally expected to be higher in males under full XCI, as male hemizygosity and XCI in females lead to greater additive genetic variance in chrX in males(*26*), assuming broadly comparable liability variance between sexes. Consistent with such expectation, chrX showed a generally stronger male bias than the autosomes across autoimmune diseases (Fig. 5B). This pattern was particularly evident for AIHypoT and RA, for which nonzero ℎ^2^was observed in both chrX and the autosomes. *h^2^_X_* were larger in males than in females for both AIHypoT (ℎ^2^*_m,X_* = 0.35% (SE = 0.12%), ℎ^2^*_f,X_* = 0.18% (SE = 0.05%)) and RA (ℎ^2^*_m,X_* = 0.44% (SE = 0.18%), ℎ^2^*_f,X_* = 0.12% (SE = 0.09%)). In contrast, ℎ^2^*_A_* were slightly larger in females than in males for both AIHypoT (ℎ^2^*_m,A_* = 11.42% (SE = 1.56%), ℎ^2^*_f,A_* = 15.08% (SE = 1.86%)) and RA (ℎ^2^*_m,A_* = 9.20% (SE = 3.18%), ℎ^2^*_f,A_* = 12.28% (SE = 3.01%)) (Fig. 5B). Similar patterns were observed in the sex-specific estimates using UKB data.

## Discussion

In this study, we conducted a systematic assessment of how common variation in chrX contributes to susceptibility across 13 autoimmune diseases. Univariate meta-analysis combing FinnGen and UK Biobank identified 16 disease-specific associations at 12 loci across seven diseases, and multivariate analysis revealed additional associations, including four novel CD loci. The associated loci implicate immune-related genes and pathways, propose new immune functions for certain chrX genes, and show both broadly shared and more disease-specific effects. By integrating genetic associations with molecular and sex-stratified evidence, we further evaluated whether XCI escape could contribute to disease susceptibility through the identified loci. *PRKX* provides the clearest example: its AIHypoT association colocalized with thyroid *PRKX* expression and TSH, showed a stronger genetic effect in females, and occurs in a tissue context with female-biased expression and prior evidence of Xi expression. These findings nominate XCI escape as a potential contributor to autoimmune susceptibility, yet larger, context-resolved studies are needed to determine how broadly this mechanism applies across loci.

As in autosomal GWAS of autoimmune diseases(*6*), many of the loci identified in our study highlight genes with key roles in immune regulation. Three of the identified chrX loci implicated genes involved in the TLR signaling pathway (*IRAK1*, *TASL, TLR7/TLR8*), disruption of which has been shown to result in the development of autoimmunity(*53*). *IRAK1* has an established role in signaling cascade of the Toll/interleukin-1 receptor family(*54*) and in autoinflammation(*55*), and the missense variant rs1059702 in *IRAK1* has previously been associated with SLE(*10*, *12*) and RA(*11*). In our study, the *IRAK1*/*MECP2* locus showed broad and consistent risk-increasing effects across the autoimmune diseases studied, a finding of potential therapeutical relevance given their frequent co-occurrence. Notably, IRAK1 is already being pursued as a therapeutic target (*56*). *TLR7* and *TLR8* are key components of endosomal TLR signaling, with evidence supporting increased *TLR7* signaling as contributor to systemic autoimmunity, particularly SLE(*19*, *24*, *57–59*). The AIHypoT-association lies 79-112 kb downstream of *TLR7/8*; however, our in silico follow-up analyses did not nominate either one as the effector gene, possibly due to their expression exclusive to a distinct populations of immune cells(*58–60*) that are not well represented in the eQTL datasets used here(*6*).

The *TASL* locus is an established SLE locus(*8*, *9*), and functional studies support its role in SLE pathogenesis through the TLR-IRF5 signaling (*8*, *61–63*). In our analyses, we detected an association with RA driven by a low-frequency variant rs138226034 enriched in Finland, located 189 bp downstream of the *TASL* transcription start site. The protective allele rs138226034-G showed 17-38% lower risk across RA, SLE and SjS, although the association was genome-wide significant only for RA, likely reflecting the more limited statistical power for SLE and SjS. Earlier SLE studies that did not include rs138226034, implicated a more common synonymous variant, rs887369, 18 kb away(*8*, *9*). In our analyses, rs138226034 was the only variant in the credible set and may largely explain the previous SLE associations observed at this locus. Its RA association colocalized with caQTL at *TASL* promoter with rs138226034-G associated with reduced chromatin accessibility in T cells(*38*). Together, these findings illustrate the value of population-specific datasets and reference panels for resolving association signals at established autoimmune loci. However, because *TASL* has been found to express predominantly in plasmacytoid dendritic cells, B cells and monocytes rather than T cells(*62*), and no eQTL was detected, the effect of rs138226034-G on *TASL* expression in the relevant immune cells remains to be established.

Interestingly, two loci converged on LysoPS-related G protein-coupled receptor signaling: the autoimmune thyroid conditions and T1D locus near *GPR174*/*P2RY10* and the IBD locus near *GPR34*. The *GPR174*/*P2RY10* locus has been previously associated with autoimmune thyroid conditions(*13*, *15*, *64*) and Addison’s disease(*65*), and its relevance to autoimmunity is supported by recent functional studies implicating the roles of both GPR174 and P2RY10 in immunity(*27–29*). Colocalization with *GPR174* eQTL in CD4+ naïve regulatory T cells further prioritized *GPR174* as a candidate effector gene(*66*). The *CASK/GPR34* locus showed a largely IBD-specific pattern of an effect, with *GPR34* being a possible effector gene as a previous study found that LysoPS-GPR34 signaling in innate immune cells supports tissue repair after colon injury(*30*).

Beyond locus discovery, chrX provides an opportunity to examine how sex-specific dosage regulation may intersect with genetic effects on disease risk. Ten out of 16 loci identified in our univariate meta-analyses and multivariate analyses mapped within or near previously reported XCI escapees. At several of these loci, the reported escape gene itself (e.g. *PRKX*, *TASL*, *VSIG4*, *GPR174*, *FIRRE*, *CD40LG*, *IRAK1*) was a plausible candidate effector, supported by the physical location of the lead variant, previous functional evidence, and/or colocalization. In particular, eQTL colocalization prioritized *PRKX* in thyroid and *GPR174* in CD4+ naïve T cells. These observations nominate XCI escape as a potential contributor to disease risk at some autoimmune loci.

Among the identified loci, *PRKX* provided the clearest evidence consistent with the contribution of escape from XCI. The opposite effects of the *PRKX* locus on hypo- and hyperthyroid autoimmune conditions, together with colocalization with TSH and abundant thyroid *PRKX* expression (*67*, *68*), newly propose a role for PRKX in thyroid hormone regulation. *PRKX* is a constitutive XCI escapee with evidence of expression from the inactive X and higher expression in females across multiple tissues, including the thyroid, supporting female-biased gene dosage in the disease relevant context. The observed concordant female-biased pattern across disease risk (AIHypoT), endophenotype (TSH) and molecular regulation (*PRKX* expression in thyroid), is accordingly consistent with escape from XCI, i.e., additional genetic effects in females from the inactive X. However, direct evidence that genetic variation regulates Xi-derived *PRKX* expression in the thyroid would be needed to confirm this mechanism at the locus. These findings add to the still-limited human genetic evidence relevant to the long-standing hypothesis that XCI escape contributes to autoimmune susceptibility. At the same time, the direction of the expression association argues against a simple interpretation in which greater *PRKX* dosage in females due to escape directly increases disease risk: in our analyses lower *PRKX* expression was associated with increased risk for AIHypoT. One possible explanation is that higher baseline *PRKX* expression in females creates a thyroid environment that is more sensitive to reductions in *PRKX* expression, such that the same risk allele has a greater impact on disease risk in females. Given how little is known about PRKX function in the thyroid, this remains hypothetical and will require further functional work.

The *GPR174*/*P2RY10* locus illustrates an example where the relationship between XCI biology and disease association remains more partial. *GPR174* is a facultative escapee with reported escape status differing across studies or contexts(*20*, *21*, *33*, *34*) and shows lower levels of Xi expression compared to *PRKX*(*34*); in CD4+ naïve regulatory T cells there is no direct evidence for Xi expression(*33*) but typical to escapee genes *GPR174* shows female-biased expression in this cellular context (*33*). The direction of the disease association and eQTL effect at this locus is compatible with the possibility that higher *GPR174* expression in females contributes to higher female risk in autoimmunity. However, we observed no sex difference in genetic effects at this locus, suggesting that sex differences in expression level may be too subtle to be detected as sex-biased genetic effects, may be buffered at disease level, or that allelic regulation differs between active and inactive X in this locus.

Taken together, our findings highlight the importance of considering XCI in chrX autoimmune genetics. Connecting genetic associations, sex-biased expression, and escape from XCI, nevertheless, requires careful interpretation. An important first step is to establish whether a candidate effector gene for a given locus is expressed from the inactive X in the disease-relevant tissue or cell type, and how this varies across contexts and individuals. Such evidence would identify where escape could contribute to sex differences in gene dosage and, potentially, population-level differences in disease susceptibility. Current maps of escapees are, however, limited to either handful of samples or unstimulated immune cells, which may miss cases of variable or highly context dependent escape, as is established for *TLR7*(*24*). Where Xi expression is established, the magnitude of female-biased expression in the given context may provide an indication of the scale of the additional dosage associated with escape(*49*), although it remains an indirect measure and does not by itself show if and how the dosage difference affects disease risk.

Further, while often assumed in genetic studies, escape-related differences in baseline expression need not produce sex-biased genetic effects. Detecting such effects depends on the uncertain assumption that genetic variants have similar regulatory effects when located on the inactive and active X chromosomes. Our findings at *PRKX*, together with our previous example at *ITM2A*(*26*), are consistent with this possibility, but generally examples remain sparse. It is unclear whether this reflects a limited role of local genetic variation in modifying inactive X expression or whether the genetic effects from inactive X are sufficiently subtle rendering them difficult to detect with current sample sizes. Thus, the absence of sex-biased genetic effects does not rule out a role for escape in disease biology: escape may affect gene dosage between sexes while remaining largely distinct from the regulatory effects of nearby genetic variants.

Beyond individual loci and potential mechanisms, we also assessed the aggregate contribution of chrX variation to autoimmune disease susceptibility. At the chromosome level, we found that additive variance attributable to chrX was approximately 2.1% of the autosomal additive variance, consistent with our previous estimates across complex traits(*26*). **h^2^_X_** is non-zero in at least three autoimmune diseases, namely T1D, AIHypoT, and RA. For several other diseases, however, **h^2^_X_** estimates could not be estimated with confidence, particularly for less-powered phenotypes (for example, SLE had the smallest sample size with effective sample size of 1301 in FinnGen), highlighting the need for larger disease-specific datasets and meta-analyses for more reliable quantification of the contribution of chrX. In the sex-specific analyses, the higher **h^2^_X_** estimates observed in males, despite the female predominance of many autoimmune diseases, is expected from chrX ploidy and XCI. This points to an interesting balance between sexes in regard of the role of chrX in diseases: in males, allelic effects in chrX are fully exposed due to hemizygosity and genotypic variance in chrX is higher than in females due to XCI; in females, escape from XCI can increase dosage at disease relevant genes. Both patterns reflect sex-specific consequences of chrX biology although at different scales and layers of regulation.

Several limitations should be considered. First, although our study represents a large cross-disease analysis of chrX, statistical power was not uniform across diseases, and sex-stratified analyses were particularly limited for less prevalent diseases such as SLE. Second, our analyses focused on common variants and therefore do not capture contributions from rare variants, structural variants, or cell-type-specific epigenetic mechanisms. Third, our analyses are based on the assumption of XCI being random in female; however, XCI can be skewed, and the degree of skewing has been reported to increase with age(*69*, *70*). Such age-related skewing could influence effective chrX gene dosage in relevant immune cell populations, but evidence linking skewed XCI to autoimmune disease susceptibility remains mixed(*71*, *72*) and cannot be evaluated directly using association summary statistics alone. Fourth, our colocalization analyses relied predominantly on eQTL results from healthy individuals and may therefore miss disease- or cell-state-specific regulatory effects. Recent single-cell eQTL mapping in SLE patients showed that most SLE relevant colocalizations were not detected in a large healthy cohort(*73*), highlighting the potential value of patient-derived, cell-type-specific regulatory maps for interpreting disease associations.

Overall, our study provides a cross-disease map of common associations in chrX with autoimmune susceptibility, implicating both shared immune-related loci and disease-specific effects. Integration with molecular and sex-stratified data nominates XCI escape as a potential contributor at selected loci, most notably *PRKX*. These findings emphasize the importance of considering XCI as part of chrX autoimmune biology and motivate studies that map Xi expression and its regulation in disease-relevant tissues and cell states. Such evidence will help determine when escape contributes to sex differences in gene dosage and when it also modifies genetic effects on disease risk.

## Materials and methods

### Cohorts, phenotype definition and meta-analyses

We identified individuals using electronic health registry data from the national biobank-based cohorts FinnGen and UKB. Written informed consent was obtained from all study participants at recruitment. The detailed permits and biobank decisions are provided in the Supplementary Text.

In FinnGen, case or control status was assigned to individuals using ICD-8, -9, and -10 codes, medications, and procedures. Detailed phenotype definitions for FinnGen are available at https://r12.risteys.finngen.fi/ using the endpoint name listed in “Endpoint name” column under “FinnGen” in Table S1. In UKB, AS, MS, PSC, RA, SLE, and T1D were matched to Phecodes, which are endpoints defined based on ICD-9 and -10 codes in the Pan-UKBB study(*74*). Phecodes are listed in “Endpoint name” column under “UKB” in Table S1. For AIHyperT, CD, GD, AIHypoT, IBD, psoriasis, and SjS, phenotypes were created by executing the FinnGen phenotype definition using the ICD codes, medication (UKB field IDs: 20003 and 42039), and procedures (UKB field ID: 1432), as detailed in Table S1.

For the FinnGen cohort, GWAS was performed using REGENIE (v.2.2.4) pipeline (https://github.com/FINNGEN/regenie-pipelines), in which a logistic mixed model was used for binary phenotypes. Analyses were adjusted for age, sex, genotyping batches, and the first ten genetic principal components. A subset of imputed variants with an imputation score INFO ≥ 0.95, ≤ 3% missingness and MAF ≥ 0.01 were LD-pruned with a 1.5 Mb window and an *r*^2^ threshold of 0.2 resulting in 188,153 well imputed independent variants for genetic relatedness in step 1. Firth approximation was applied for variants with initial association *P*-value < 0.01. For the UKB cohort, GWAS was performed using the SAIGE pipeline implemented in the Pan UKBB project(*74*) (https://pan.ukbb.broadinstitute.org/docs/qc), adjusted for age, sex, age*sex, age^2^, age^2^*sex and the first ten genetic principal components. Summary statistics from both cohorts were combined using an inverse-variance weighted fixed-effect meta-analysis (https://github.com/FINNGEN/META_ANALYSIS/). We focused on variants with MAF ≥ 0.01 and INFO ≥ 0.8.

### Sex-specific GWAS

In FinnGen, sex-specific GWAS were performed for all 13 autoimmune diseases using the same REGENIE (v.2.2.4) pipeline (https://github.com/FINNGEN/regenie-pipelines) as in the sex-combined analyses mentioned above, with the exception that sex was not included as a covariate. In UKB, sex-specific GWAS were performed for AIHypoT and RA using REGENIE v4.1, with age, genotyping batches, and the first ten genetic principal components as covariates. Genotyped variants (excluding variants in a common inversion at 8:8055789-11980649 (GRCh37) and the MHC region at 6: 28477797-33448354 (GRCh37))(*74*) with an MAF ≥ 1%, genotype missingness ≤ 10%, minor allele count ≥ 20 and HWE *P*-value ≥ 1 x 10^-6^ were LD-pruned within a 1000 variants window using a *r*^2^ threshold of 0.9 and a step size of 100 resulting in 533,308 high quality genotyped variants for genetic relatedness in step 1. Firth approximation was applied to variants with initial association *P*-value < 0.05.

### TSH GWAS

For FinnGen participants, TSH measurements were obtained from the Kanta national laboratory database, which aggregates test results from healthcare providers across Finland from 2014 to 2023(*38*). For each individual, we used median of all available TSH measurements during this period. Median TSH values were inverse-normal transformed separately for the sex-combined sample, females, and males. GWAS were performed using the same REGENIE pipeline used for the sex-combined and sex-specific autoimmune disease analyses, except that TSH was analyzed as a quantitative phenotype.

### Locus definition and fine-mapping

For a variant with a *P*-value < 1x 10^-6^, a region of 1.5 Mb around the variant was defined as an associated region. Overlapping regions were merged and considered as the same associated locus. The loci were further merged if their lead variants were in LD (*r*^2^ ≥ 0.1). We defined the lead variant as the variant with the lowest *P*-value in its locus.

Using meta-analysis summary statistics and LD information from FinnGen, we fine-mapped all identified association regions in which the *P*-value of the lead variant is below 1 x 10^-6^ using Sum of Singe Effects (SuSiE) Regression(*36*) in the FinnGen fine-mapping pipeline (https://github.com/FINNGEN/finemapping-pipeline). We used a 3 Mb window (± 1.5 Mb) around each lead variant (merging overlapping regions) and allowed at maximum 10 causal variants in a locus. Good quality credible sets were defined as those with the minimum *r*^2^ > 0.25 within the credible sets.

### Combined genotype analysis at the *TASL* locus

To investigate the contributions of the Finnish-enriched variant rs138226034 and the previously reported SLE-associated variant rs887369 at the *TASL* locus, we grouped individuals according to their combined genotypes at the two variants in FinnGen. Genotypes were coded as the number of minor alleles rs887369-A and rs138226034-G, respectively (0, 1, 2 in females; 0, 2 in males). We assessed associations between genotype combinations and RA, SLE and SjS using logistic regression (glm, binomial family in R), with the 0|0 group as the reference and each other genotype group represented by its own indicator variable, adjusting for age, sex, genotyping batches, and the first ten genetic principal components.

### Analysis of overlapping association signals across autoimmune diseases

To identify loci for which associations of multiple diseases can be attribute to the same variant, we determined physically overlapping pairs of loci (the *GPR174*/*P2RY10* and the *IRAK1*/*MECP2* loci). We then calculated LD (*r*^2^) in FinnGen between the respective top variants and an *r*^2^ threshold of 0.1 was used to determine overlapping loci. Additionally, we performed colocalization analyses using the “coloc.abf” function from the R package “coloc”(*75*) for these two loci using the meta-analysis summary statistics. A colocalization was defined by coloc posterior probability of H4 (PP(H4)) > 70%.

### Colocalization with eQTLs and laboratory measurements

We tested for shared causal variants between disease associations and eQTLs using expression data from the EMBL-EBI eQTL catalogue (https://www.ebi.ac.uk/eqtl/Studies/) that were fine-mapped previously(*37*, *68*). For the primary interpretation, we considered blood and immune cells for all autoimmune diseases, and additionally thyroid, pituitary, hypothalamus for all autoimmune thyroid conditions, liver for PSC, and small intestine and colon for IBD. We also tested for shared causal variants between disease associations and genetic associations with laboratory measurements from healthcare providers across Finland, available through FinnGen’s Kanta lab values. The detailed pipeline of preprocessing and quality control of Kanta lab values are available at https://github.com/FINNGEN/kanta_lab_preprocessing.

We performed colocalization using FinnGen’s colocalization pipeline, which implements the SuSiE fine-mapping-based colocalization approach from the coloc framework(*76*). For each pair of overlapping credible sets (CSs), we calculated PP(H4) and causal posterior agreement (CLPA), which quantifies concordance between fine-mapping results from two datasets that is approximately independent of CS size(*77*). CLPA was computed as the sum of the minimum fine-mapping PIP between the two datasets across variants in the overlapping CS. A CLPA value of one indicates perfect concordance between the two CSs. We defined colocalized signals as those with good quality credible sets in both association analyses and with PP(H4) > 70% and CLPA > 0.1.

We additionally examined colocalization results from the FinnGen single-cell multiome study based on 1,108 FinnGen participants (*38*), which analyzed genome-wide significant associations (*P*-value < 5 × 10^-8^) from FinnGen R12 with eQTLs and caQTLs (https://cascade.finngen.fi/). We filtered these results using the same PP(H4) and CLPA criteria described above.

### Bayesian classification of loci associated with autoimmune thyroid conditions

We used linemodels(*44*) (https://github.com/mjpirinen/linemodels) to distinguish shared and distinguish effects in two pairwise comparisons: AIHypoT versus GD and AIHypoT versus AIHyperT, focusing on the set of AIHypoT-associated loci in chrX. As input, we used the genetic effect size estimates (*β*), and corresponding standard errors (SE) from FinnGen GWAS of AIHypoT, GD, and AIHyperT. To place effects on a comparable scale across allele frequencies, we scaled both *β* and SE by multiplying by 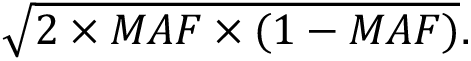 For each comparison, we included two models with “slope” defined relative to the genetic effects for AIHypoT: a shared effect model (initial slope = 1) and an opposite effect model (initial slope =-1). The initial scale parameters were set as 0.029 for GD and 0.037 for AIHyperT, corresponding to the larger standard deviations of the scaled effects in each phenotype pair. The correlation parameters were set at 0.995 to allow for some deviation from the fitted slope. Case-control overlap (Fig. S7A) was accounted for by setting the r.lkhood parameters calculated using “beta.cor.case.control” (0.036 for GD and 0.029 for AIHyperT). We used “line.models.optimize” to optimize the slopes and scale parameters, which were fixed to be equal for both traits in each analysis. This resulted in optimized scale values of 0.033 for GD and 0.029 for AIHyperT, shared effect slopes of 1.63 for GD and 2.24 for AIHyperT, and opposite effect slopes of -0.52 for GD and -0.28 for AIHyperT. After optimization, “line.models.with.proportions” with 1000 iterations with a burn-in period of 100 iterations was used to compute a posterior probability for each model per variant. Variants were assigned to a model if the posterior probability is larger than 0.8; otherwise, they were assigned as “uncategorized”.

### Comparisons of genetic effect sizes between sexes

The significance of differences between male- and female-specific effect estimates was evaluated using a two-sided z-test. For each variant, we calculated

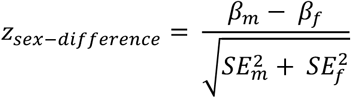

where *β_m_* and *β_f_* are the male- and female-specific effect estimates, respectively, and *SE_m_* and *SE_f_* are their corresponding standard errors. Two-sided *P*-values were obtained from the standard normal distribution.

### Estimation of heritability in chrX and the autosomes

We used LDSC(*52*) to estimate *h^2^_A_* and *h^2^_X_* of each autoimmune disease. For the analyses in FinnGen, we computed Finnish LD scores from 8,554 individuals from the SiSu v4 imputation panel using HapMap3 variants (1,217,312 autosomal variants, 38,008 chrX variants), with a 1 cM window (“--ld-wind-cm 1”). For chrX, only female samples (n = 1535) were used for LD score estimation. For the analyses in UKB, we used pre-computed European LD scores from the 1000 Genomes for the autosomes(*52*) and chrX LD scores computed from 328 European females using 38,498 HapMap3 variants from the 1000 Genomes, also with a 1 cM window. *h^2^_A_* were estimated separately in males, females and sex-combined; *h^2^_X_* were estimated in males and females; sex-combined *h^2^_X_* was estimated as the average of the male- and female-specific estimates as in(*26*). For liability scale transformation, we used disease prevalence estimated in FinRegistry(*78*) for FinnGen and sample prevalence for UKB as the population prevalences (numeric values available in Table S13). To quantify the contribution of chrX ℎ^2^ relative to autosomes, we calculated the ratio *h^2^_X_*/*h^2^_A_* as described previously(*26*).

Although HLA is a major genetic contributor to autoimmune diseases, it was excluded from the LDSC analyses due to its complex LD structure. We therefore separately estimated the additive variance explained by the top HLA allele for each autoimmune disease and compared it with non-HLA autosomal additive variance (Fig. S12; Table S11), observing a median HLA: non-HLA ratio of 0.090 in the autosomes.

### Multivariate analysis

We performed multivariate association analysis using MTAG(*45*) for nine genetically correlated autoimmune diseases (Fig. S7) with the Finnish LD scores as the reference panel. MTAG also provides maxFDR, an upper bound on the false discovery rate under the MTAG assumptions. Since calculating maxFDR jointly across all traits would be computationally challenging at this scale, we computed maxFDR for each pair of included autoimmune diseases and report these values in Table S10. The pairwise maxFDR, the upper bound for the false discovery rate, ranging from 7.76 × 10^-7^ for CD to 0.40 for PSC.

## Data Availability

The data used in this study is available through FinnGen upon application (https://www.finngen.fi/en/researchers/accessing). Supplementary Materials includes Supplementary Text, Figures S1-S12 and Tables S1-S13.

## Acknowledgements

We thank all UK Biobank and FinnGen participants as well as the principal investigators, laboratory personnel, and data-management teams behind these efforts. The research has been conducted using the UK Biobank Resource under application number 22627. Full FinnGen funders and FinnGen acknowledgments are provided in the Supplementary Text.

## Author Contributions

Conceptualization: Y.F. and T.T. Methodology: Y.F., T.T., M.P., M.M. Investigation: Y.F., T.T., P.D.B.P. Formal analysis: Y.F. Visualization: Y.F. Supervision: T.T. and M.P. Writing—original draft: Y.F. Writing—review & editing Y.F., T.T., M.P.

