## Supplementary Materials for "X chromosome-wide association studies of autoimmune diseases highlight immune pathways and a potential role for X inactivation escape"

### Supplementary Text

#### FinnGen Ethics statement

Study subjects in FinnGen provided informed consent for biobank research, based on the Finnish Biobank Act. Alternatively, separate research cohorts, collected prior the Finnish Biobank Act came into effect (in September 2013) and start of FinnGen (August 2017), were collected based on study-specific consents and later transferred to the Finnish biobanks after approval by Fimea (Finnish Medicines Agency), the National Supervisory Authority for Welfare and Health. Recruitment protocols followed the biobank protocols approved by Fimea. The Coordinating Ethics Committee of the Hospital District of Helsinki and Uusimaa (HUS) statement number for the FinnGen study is Nr HUS/990/2017.

The FinnGen study is approved by Finnish Institute for Health and Welfare (permit numbers: THL/2031/6.02.00/2017, THL/1101/5.05.00/2017, THL/341/6.02.00/2018, THL/2222/6.02.00/2018, THL/283/6.02.00/2019, THL/1721/5.05.00/2019 and THL/1524/5.05.00/2020), Digital and population data service agency (permit numbers: VRK43431/2017-3, VRK/6909/2018-3, VRK/4415/2019-3), the Social Insurance Institution (permit numbers: KELA 58/522/2017, KELA 131/522/2018, KELA 70/522/2019, KELA 98/522/2019, KELA 134/522/2019, KELA 138/522/2019, KELA 2/522/2020, KELA 16/522/2020), Findata permit numbers THL/2364/14.02/2020, THL/4055/14.06.00/2020, THL/3433/14.06.00/2020, THL/4432/14.06/2020, THL/5189/14.06/2020, THL/5894/14.06.00/2020, THL/6619/14.06.00/2020, THL/209/14.06.00/2021, THL/688/14.06.00/2021, THL/1284/14.06.00/2021, THL/1965/14.06.00/2021, THL/5546/14.02.00/2020, THL/2658/14.06.00/2021, THL/4235/14.06.00/2021, Statistics Finland (permit numbers: TK-53-1041-17 and TK/143/07.03.00/2020 (earlier TK-53-90-20) TK/1735/07.03.00/2021, TK/3112/07.03.00/2021) and Finnish Registry for Kidney Diseases permission/extract from the meeting minutes on $4^{th}$ July 2019.

The Biobank Access Decisions for FinnGen samples and data utilized in FinnGen Data Freeze 12 include: THL Biobank BB2017_55, BB2017_111, BB2018_19, BB_2018_34, BB_2018_67, BB2018_71, BB2019_7, BB2019_8, BB2019_26, BB2020_1, BB2021_65, Finnish Red Cross Blood Service Biobank 7.12.2017, Helsinki Biobank HUS/359/2017, HUS/248/2020, HUS/430/2021 §28, §29, HUS/150/2022 §12, §13, §14, §15, §16, §17, §18, §23, §58, §59, HUS/128/2023 §18, Auria Biobank AB17-5154 and amendment #1 (August 17 2020) and amendments BB_2021-0140, BB_2021-0156 (August 26 2021, Feb 2 2022), BB_2021-0169, BB_2021-0179, BB_2021-0161, AB20-5926 and amendment #1 (April 23 2020) and it´s modifications (Sep 22 2021), BB_2022-0262, BB_2022-0256, Biobank Borealis of Northern Finland_2017_1013, 2021_5010, 2021_5010 Amendment, 2021_5018, 2021_5018 Amendment,

2021_5015, 2021_5015 Amendment, 2021_5015 Amendment_2, 2021_5023, 2021_5023 Amendment, 2021_5023 Amendment_2, 2021_5017, 2021_5017 Amendment, 2022_6001, 2022_6001 Amendment, 2022_6006 Amendment, 2022_6006 Amendment, 2022_6006 Amendment_2, BB22-0067, 2022_0262, 2022_0262 Amendment, Biobank of Eastern Finland 1186/2018 and amendment 22§/2020, 53§/2021, 13§/2022, 14§/2022, 15§/2022, 27§/2022, 28§/2022, 29§/2022, 33§/2022, 35§/2022, 36§/2022, 37§/2022, 39§/2022, 7§/2023, 32§/2023, 33§/2023, 34§/2023, 35§/2023, 36§/2023, 37§/2023, 38§/2023, 39§/2023, 40§/2023, 41§/2023, Finnish Clinical Biobank Tampere MH0004 and amendments (21.02.2020 & 06.10.2020), BB2021-0140 8§/2021, 9§/2021, §9/2022, §10/2022, §12/2022, 13§/2022, §20/2022, §21/2022, §22/2022, §23/2022, 28§/2022, 29§/2022, 30§/2022, 31§/2022, 32§/2022, 38§/2022, 40§/2022, 42§/2022, 1§/2023, Central Finland Biobank 1-2017, BB_2021-0161, BB_2021-0169, BB_2021-0179, BB_2021-0170, BB_2022-0256, BB_2022-0262, BB22-0067, Decision allowing to continue data processing until $31^{st}$ Aug 2024 for projects: BB_2021-0179, BB22-0067,BB_2022-0262, BB_2021-0170, BB_2021-0164, BB_2021-0161, and BB_2021-0169, and Terveystalo Biobank STB 2018001 and amendment $25^{th}$ Aug 2020, Finnish Hematological Registry and Clinical Biobank decision $18^{th}$ June 2021, Arctic biobank P0844: ARC_2021_1001.

#### Sensitivity analysis for autoimmune thyroid diseases

Since diagnoses of autoimmune thyroid diseases often overlap (Fig. S7), we tested whether excluding individuals diagnosed with more than one autoimmune thyroid conditions would affect the estimated effect using FinnGen data. We observed no significant changes in effect sizes when restricting the analysis to individuals diagnosed with only one of the three autoimmune thyroid conditions (Fig. S7B).

### Supplementary Figures

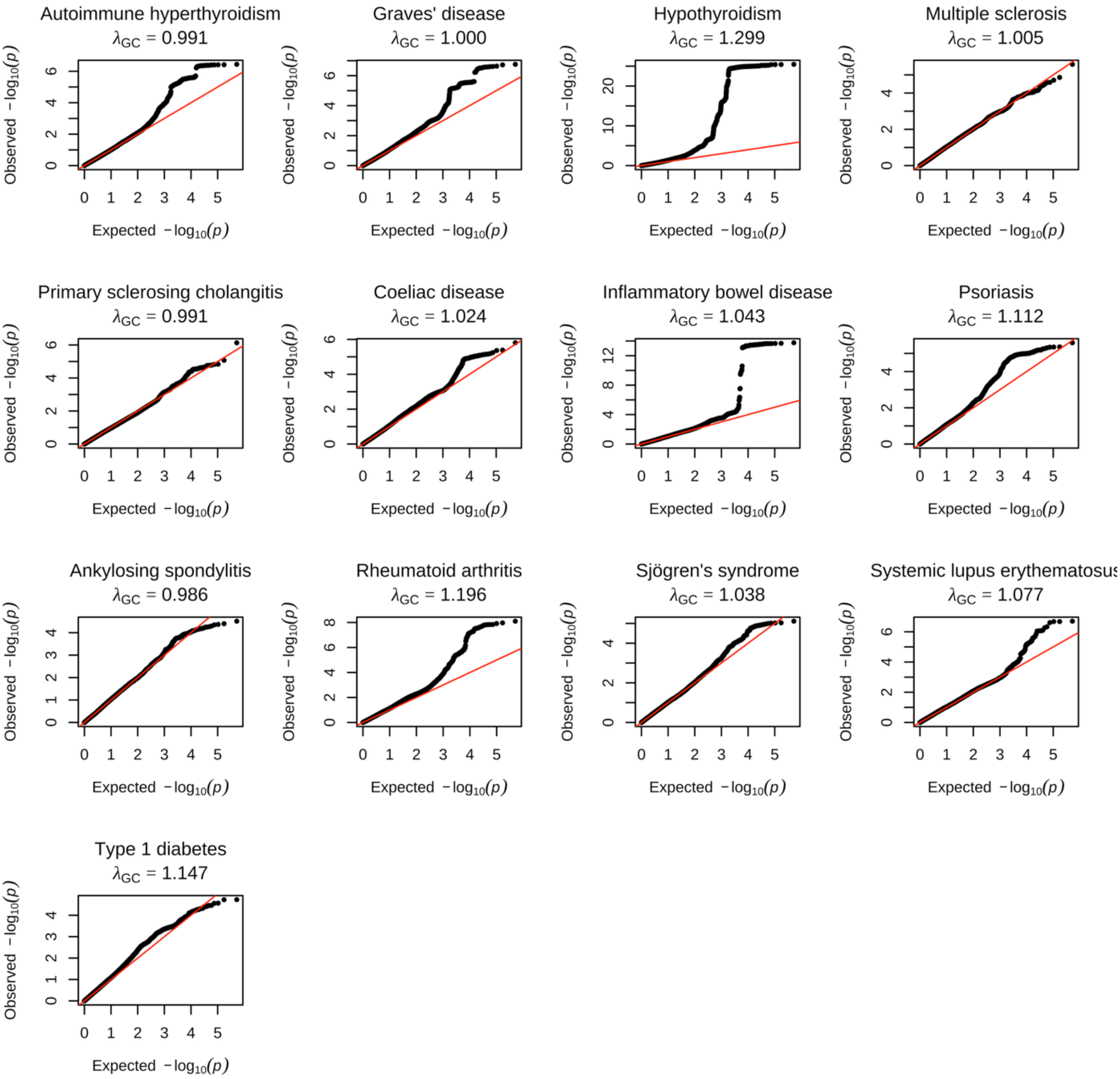


**Fig. S1.** The quantile-quantile plots and genomic inflation factors ($\lambda_{GC}$) of all autoimmune diseases. The *P*-values from meta-analysis of variants with cross-cohort minor allele frequency (MAF) ≥ 0.01 and imputation INFO score ≥ 0.8.

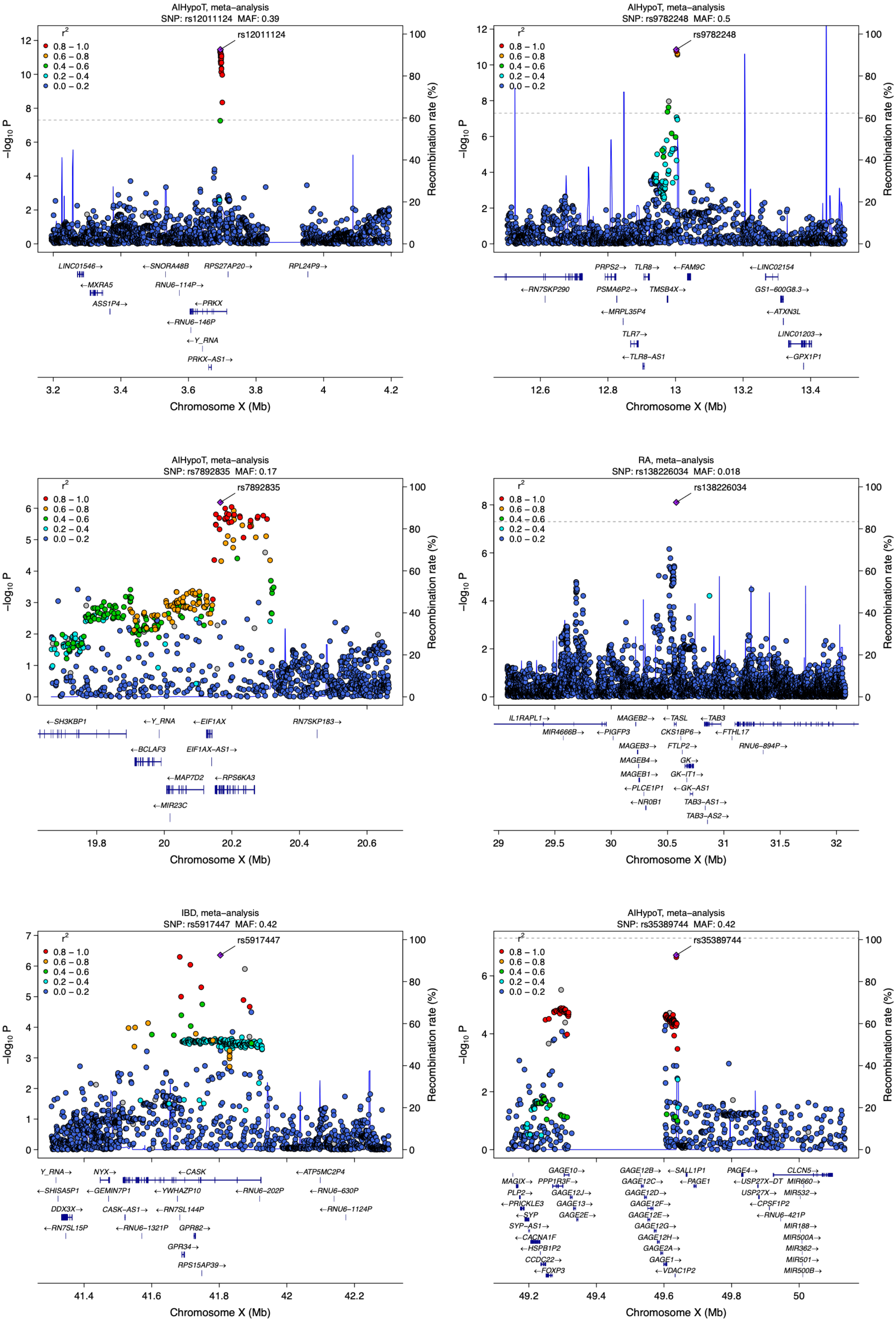

AIHypoT, meta−analysis
SNP: rs12011124 MAF: 0.39
$r^2$
0.8 − 1.0
0.6 − 0.8
0.4 − 0.6
0.2 − 0.4
0.0 − 0.2
rs12011124
$-\log_{10}$ P
0 2 4 6 8 10 12
Recombination rate (%)
0 20 40 60 80 100
LINC01546→
←SNORA48B
RPS27AP20→
RPL24P9→
←MXRA5
RNU6−114P→
ASS1P4→
←PRKX
←RNU6−146P
←Y_RNA
PRKX−AS1→
3.2 3.4 3.6 3.8 4 4.2
Chromosome X (Mb)

AIHypoT, meta−analysis
SNP: rs9782248 MAF: 0.5
$r^2$
0.8 − 1.0
0.6 − 0.8
0.4 − 0.6
0.2 − 0.4
0.0 − 0.2
rs9782248
$-\log_{10}$ P
0 2 4 6 8 10 12
Recombination rate (%)
0 20 40 60 80 100
PRPS2→
TLR8→
←FAM9C
←LINC02154
←RN7SKP290
PSMA6P2→
TMSB4X→
GS1−600G8.3→
←MRPL35P4
←ATXN3L
TLR7→
LINC01203→
←TLR8−AS1
←GPX1P1
12.6 12.8 13 13.2 13.4
Chromosome X (Mb)

AIHypoT, meta−analysis
SNP: rs7892835 MAF: 0.17
$r^2$
0.8 − 1.0
0.6 − 0.8
0.4 − 0.6
0.2 − 0.4
0.0 − 0.2
rs7892835
$-\log_{10}$ P
0 1 2 3 4 5 6
Recombination rate (%)
0 20 40 60 80 100
←SH3KBP1
←Y_RNA
←EIF1AX
RN7SKP183→
←BCLAF3
EIF1AX−AS1→
←MAP7D2
←RPS6KA3
←MIR23C
19.8 20 20.2 20.4 20.6
Chromosome X (Mb)

RA, meta−analysis
SNP: rs138226034 MAF: 0.018
$r^2$
0.8 − 1.0
0.6 − 0.8
0.4 − 0.6
0.2 − 0.4
0.0 − 0.2
rs138226034
$-\log_{10}$ P
0 2 4 6 8
Recombination rate (%)
0 20 40 60 80 100
IL1RAPL1→
MAGEB2→
←TASL
←TAB3
MIR4666B→
←PIGFP3
CKS1BP6→
←FTHL17
MAGEB3→
FTLP2→
RNU6−894P→
MAGEB4→
GK→
MAGEB1→
GK−IT1→
←PLCE1P1
←GK−AS1
←NR0B1
TAB3−AS1→
TAB3−AS2→
29 29.5 30 30.5 31 31.5 32
Chromosome X (Mb)

IBD, meta−analysis
SNP: rs5917447 MAF: 0.42
$r^2$
0.8 − 1.0
0.6 − 0.8
0.4 − 0.6
0.2 − 0.4
0.0 − 0.2
rs5917447
$-\log_{10}$ P
0 1 2 3 4 5 6 7
Recombination rate (%)
0 20 40 60 80 100
Y_RNA→
NYX→
←CASK
←ATP5MC2P4
←SHISA5P1
←GEMIN7P1
←YWHAZP10
←RNU6−202P
←RNU6−630P
DDX3X→
CASK−AS1→
←RN7SL144P
←RNU6−1124P
←RN7SL15P
←RNU6−1321P
GPR82→
GPR34→
RPS15AP39→
41.4 41.6 41.8 42 42.2
Chromosome X (Mb)

AIHypoT, meta−analysis
SNP: rs35389744 MAF: 0.42
$r^2$
0.8 − 1.0
0.6 − 0.8
0.4 − 0.6
0.2 − 0.4
0.0 − 0.2
rs35389744
$-\log_{10}$ P
0 2 4 6
Recombination rate (%)
0 20 40 60 80 100
GAGE10→
GAGE12B→
←SALL1P1
PAGE4→
CLCN5→
MAGIX→
PPP1R3F→
GAGE12C→
←PAGE1
←USP27X−DT
MIR660→
PLP2→
GAGE12J→
GAGE12D→
USP27X→
MIR532→
←PRICKLE3
GAGE13→
GAGE12F→
←CPSF1P2
←SYP
GAGE2E→
GAGE12E→
←RNU6−421P
SYP−AS1→
GAGE12G→
MIR188→
←CACNA1F
GAGE12H→
MIR500A→
←HSPB1P2
GAGE2A→
MIR362→
CCDC22→
GAGE1→
MIR501→
←FOXP3
←VDAC1P2
MIR500B→
49.2 49.4 49.6 49.8 50
Chromosome X (Mb)

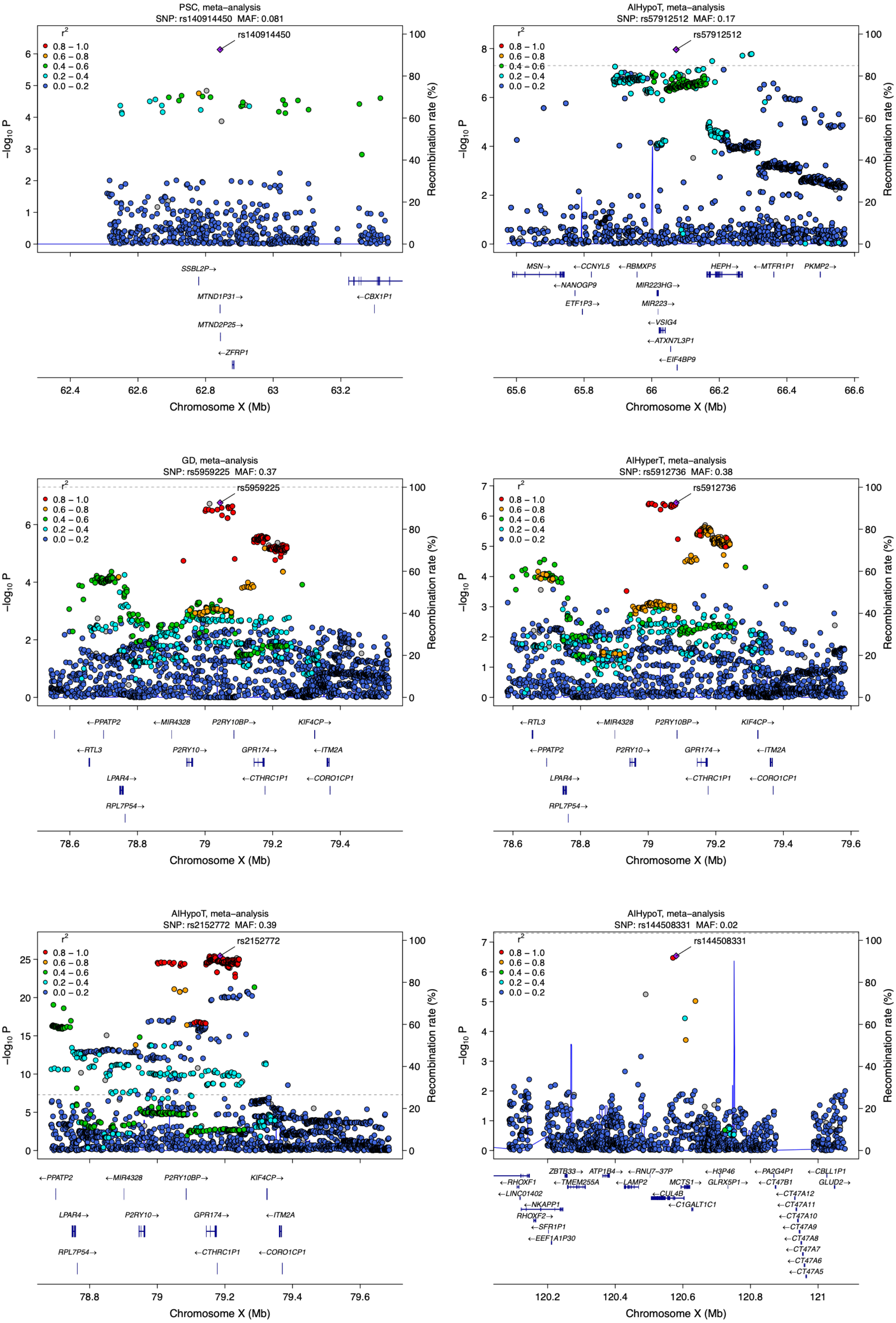

PSC, meta−analysis
SNP: rs140914450 MAF: 0.081
$r^2$
0.8 − 1.0
0.6 − 0.8
0.4 − 0.6
0.2 − 0.4
0.0 − 0.2
rs140914450
$-\log_{10}$ P
0 1 2 3 4 5 6
Recombination rate (%)
0 20 40 60 80 100
SSBL2P→
MTND1P31→
←CBX1P1
MTND2P25→
←ZFRP1
62.4 62.6 62.8 63 63.2
Chromosome X (Mb)

AIHypoT, meta−analysis
SNP: rs57912512 MAF: 0.17
$r^2$
0.8 − 1.0
0.6 − 0.8
0.4 − 0.6
0.2 − 0.4
0.0 − 0.2
rs57912512
$-\log_{10}$ P
0 2 4 6 8
Recombination rate (%)
0 20 40 60 80 100
MSN→
←CCNYL5
←RBMXP5
HEPH→
←MTFR1P1
PKMP2→
←NANOGP9
MIR223HG→
ETF1P3→
MIR223→
←VSIG4
←ATXN7L3P1
←EIF4BP9
65.6 65.8 66 66.2 66.4 66.6
Chromosome X (Mb)

GD, meta−analysis
SNP: rs5959225 MAF: 0.37
$r^2$
0.8 − 1.0
0.6 − 0.8
0.4 − 0.6
0.2 − 0.4
0.0 − 0.2
rs5959225
$-\log_{10}$ P
0 2 4 6
Recombination rate (%)
0 20 40 60 80 100
←PPATP2
←MIR4328
P2RY10BP→
KIF4CP→
←RTL3
P2RY10→
GPR174→
←ITM2A
LPAR4→
←CTHRC1P1
←CORO1CP1
RPL7P54→
78.6 78.8 79 79.2 79.4
Chromosome X (Mb)

AIHyperT, meta−analysis
SNP: rs5912736 MAF: 0.38
$r^2$
0.8 − 1.0
0.6 − 0.8
0.4 − 0.6
0.2 − 0.4
0.0 − 0.2
rs5912736
$-\log_{10}$ P
0 1 2 3 4 5 6 7
Recombination rate (%)
0 20 40 60 80 100
←RTL3
←MIR4328
P2RY10BP→
KIF4CP→
←PPATP2
P2RY10→
GPR174→
←ITM2A
LPAR4→
←CTHRC1P1
←CORO1CP1
RPL7P54→
78.6 78.8 79 79.2 79.4 79.6
Chromosome X (Mb)

AIHypoT, meta−analysis
SNP: rs2152772 MAF: 0.39
$r^2$
0.8 − 1.0
0.6 − 0.8
0.4 − 0.6
0.2 − 0.4
0.0 − 0.2
rs2152772
$-\log_{10}$ P
0 5 10 15 20 25
Recombination rate (%)
0 20 40 60 80 100
←PPATP2
←MIR4328
P2RY10BP→
KIF4CP→
LPAR4→
P2RY10→
GPR174→
←ITM2A
RPL7P54→
←CTHRC1P1
←CORO1CP1
78.8 79 79.2 79.4 79.6
Chromosome X (Mb)

AIHypoT, meta−analysis
SNP: rs144508331 MAF: 0.02
$r^2$
0.8 − 1.0
0.6 − 0.8
0.4 − 0.6
0.2 − 0.4
0.0 − 0.2
rs144508331
$-\log_{10}$ P
0 1 2 3 4 5 6 7
Recombination rate (%)
0 20 40 60 80 100
ZBTB33→
ATP1B4→
←RNU7−37P
←H3P46
←PA2G4P1
←CBLL1P1
←RHOXF1
←TMEM255A
←LAMP2
MCTS1→
GLRX5P1→
←CT47B1
GLUD2→
←LINC01402
←CUL4B
←CT47A12
←NKAPP1
←C1GALT1C1
←CT47A11
RHOXF2→
←CT47A10
←SFR1P1
←CT47A9
←EEF1A1P30
←CT47A8
←CT47A7
←CT47A6
←CT47A5
120.2 120.4 120.6 120.8 121
Chromosome X (Mb)

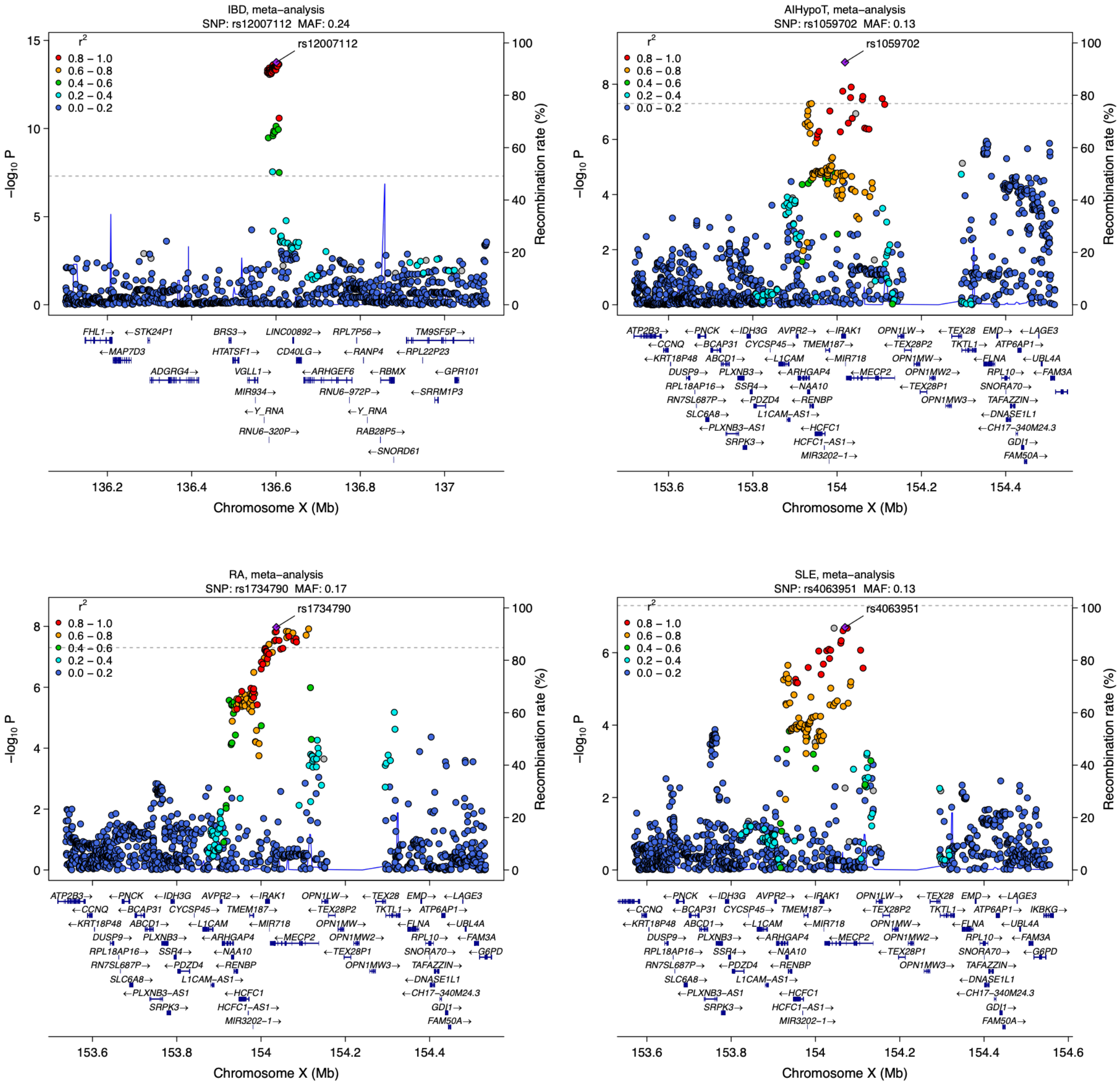


**Fig. S2.** Regional association plots of the 13 loci in the meta-analysis with $P$-value $< 1 \times 10^{-6}$ shown in the same order as in Table 1. Variant positions are on the x-axis and $-\log_{10}(P\text{-values})$ are on the y-axis. The variants included have cross-cohort MAF $\geq 0.01$ and imputation INFO score $\geq 0.8$. Each dot represents a variant and is coloured based on the linkage disequilibrium (LD) with the index variant, which is indicated as the purple diamond dot. The LD were based on the publicly available European female samples from the 1000 Genomes Project.

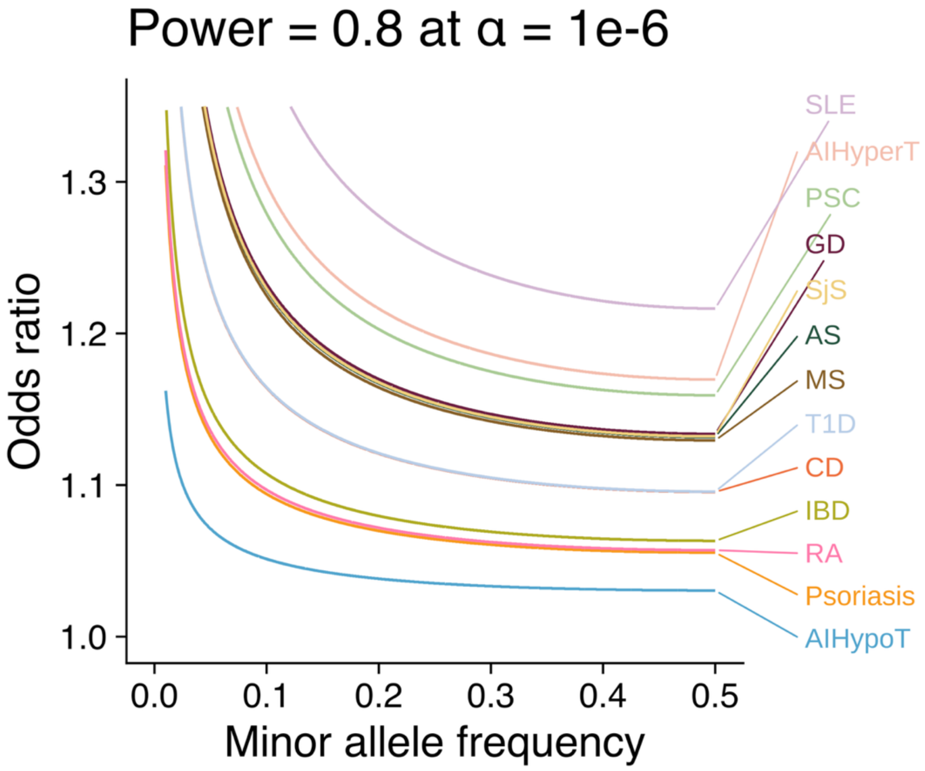


**Fig. S3.** Statistical power for each autoimmune disease in the meta-analysis. Detectable odds ratios (y-axis) with 80% statistical power at a significance threshold of $1 \times 10^{-6}$ across minor allele frequencies (x-axis) for each autoimmune disease, given the sample sizes of our meta-analysis.

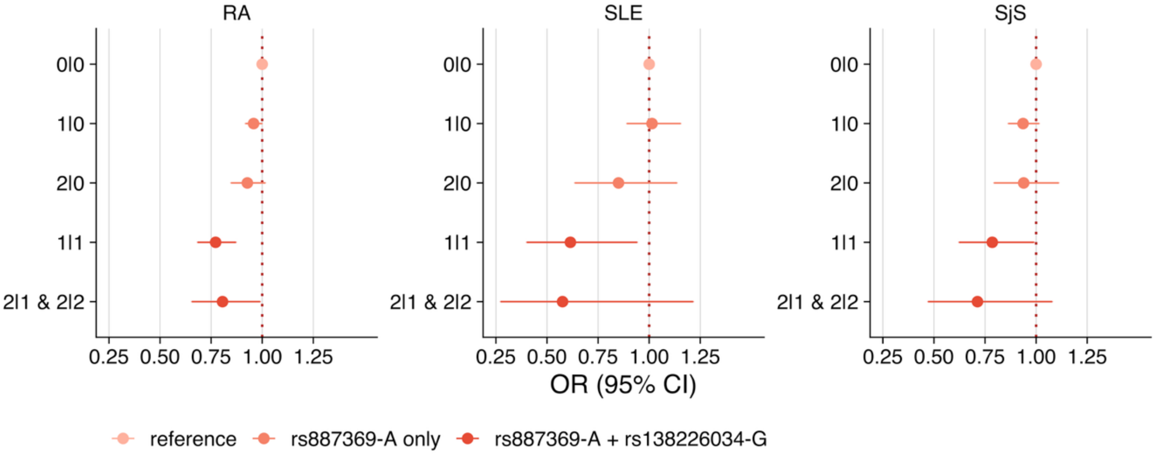


**Fig. S4.** Associations of combined rs887369 and rs138226034 genotypes at the *TASL* locus with RA, SLE and SjS in females**.** ORs and 95% CIs are shown for genotype groups with the first and second digits indicating the number of rs887369-A and rs138226034-G alleles, respectively. The OR for the genotype combinations were calculated using logistic regression including covariates for age, genotyping batches and the first ten genetic principal components, with 0|0 group as the reference group. Numeric results are reported in Table S7.

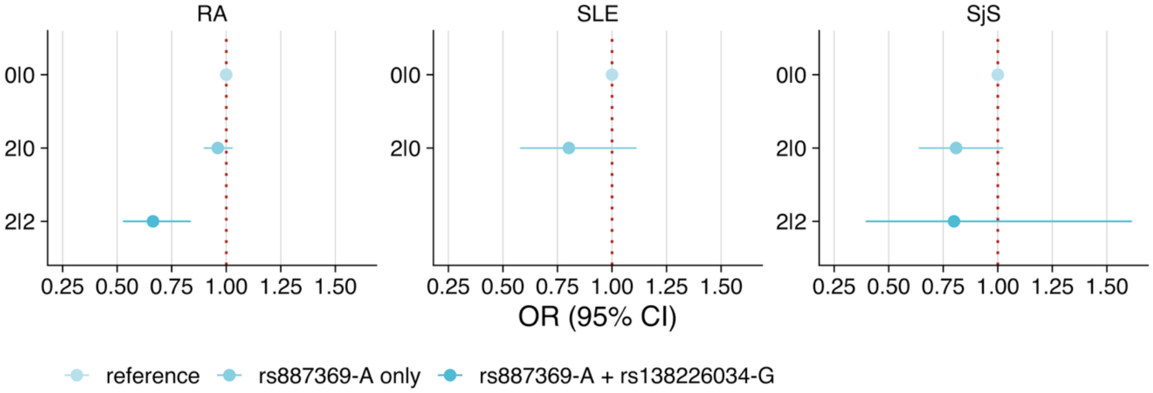


**Fig. S5.** Associations of combined rs887369 and rs138226034 genotypes at the *TASL* locus with RA, SLE and SjS in males**.** ORs and 95% CIs are shown for genotype groups with the first and second digits indicating the number of rs887369-A and rs138226034-G alleles, respectively. The OR for the genotype combinations were calculated using logistic regression including covariates for age, genotyping batches and the first ten genetic principal components, with 0|0 group as the reference group. No estimate was avaiable for the 2|2 group in SLE association due to a lack of cases. Numeric results are reported in Table S7.

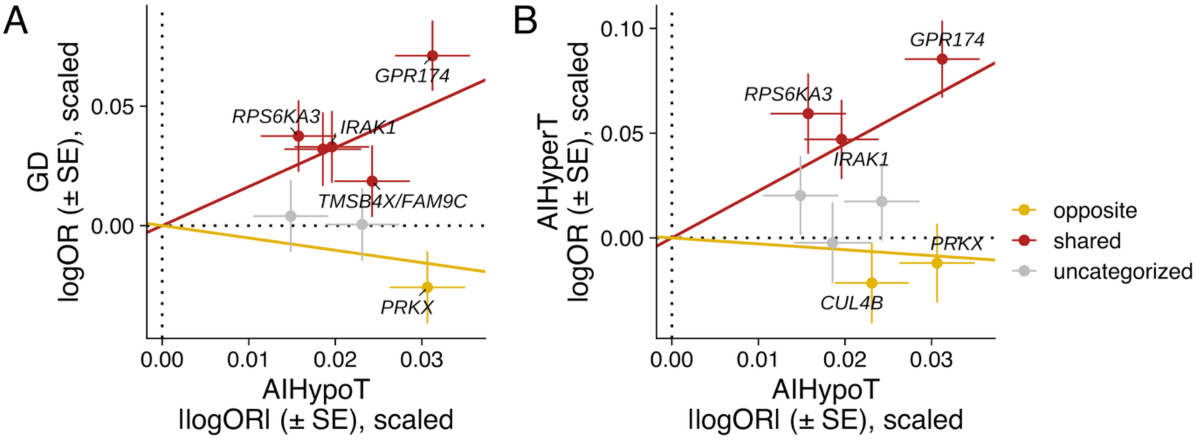


**Fig. S6.** Comparison of FinnGen effect sizes from AIHypoT with those from **(A)** GD and **(B)** AIHyperT for AIHypoT associated variants. Two models were included in the analysis: shared effect indicated by red line (optimal slope = 1.63 and 2.23 for GD and AIHyperT, respectively) and opposite effect indicated by yellow line (optimal slope = -0.52 and -0.28 for GD and AIHyperT, respectively). Each dot represents a lead variant and was colored if linemodels posterior probability is greater than 0.8. Effect sizes were scaled by $\sqrt{2 \times MAF \times (1 - MAF)}$ and for AIHypoT are shown as absolute values. Numeric results are reported in Table S8.

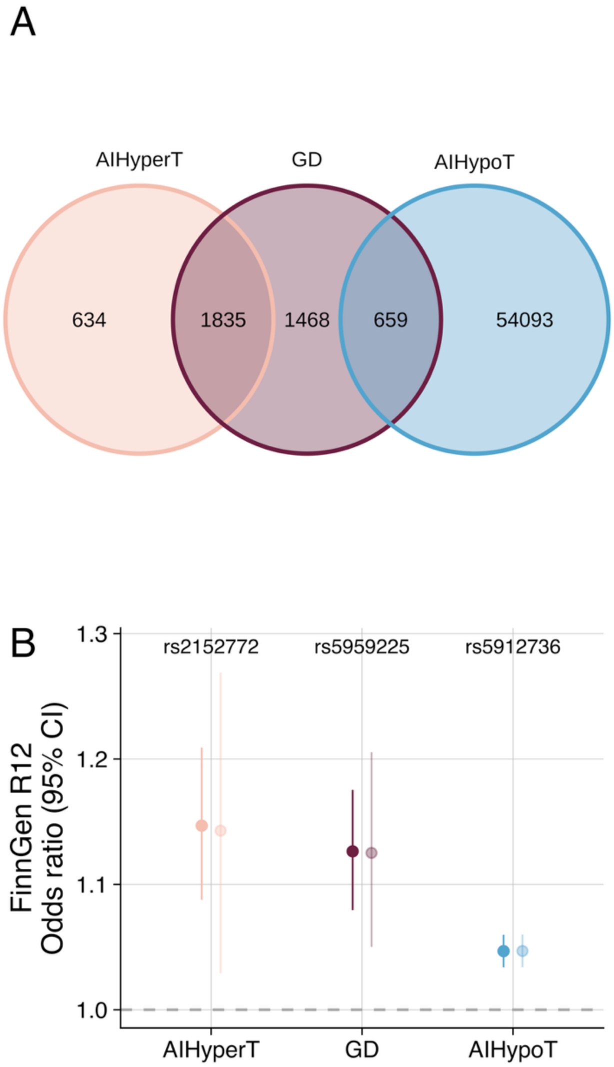


**Fig. S7. (A)** Overlap of cases in autoimmune thyroid conditions in FinnGen R12. **(B)** Comparison of the estimated odds ratio of locus 10 from main and sensitivity analyses. The solid points indicate the estimates from the main analyses and opaque points indicate the sensitivity analyses in which individuals only diagnosed with one of the three autoimmune thyroid conditions.

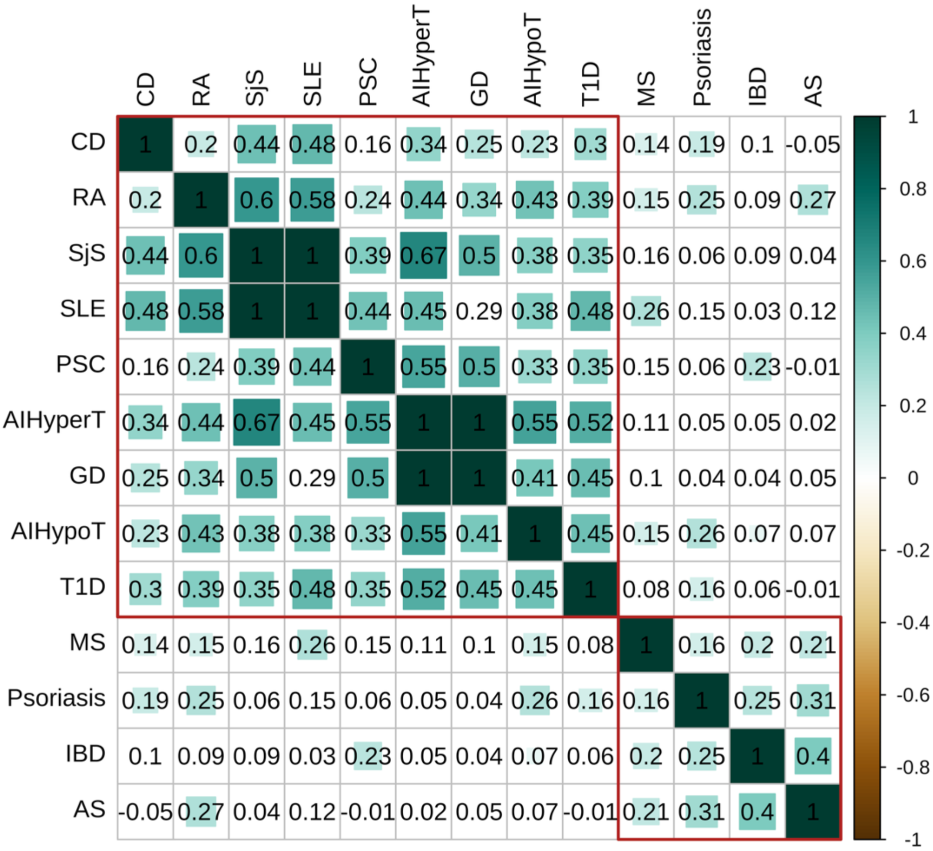


**Fig. S8.** Genetic correlations among 13 autoimmune diseases. Larger squares correspond to more significant *P*-values of estimated genetic correlation, and non-significant correlations (*P*-values > 0.05) are shown as blank tiles. Numeric genetic correlation estimates are overlaid in each tile. Rows and columns are ordered by correlation distance using hierarchical clustering using the ‘average’ method. Two major clusters are indicated red boxes.

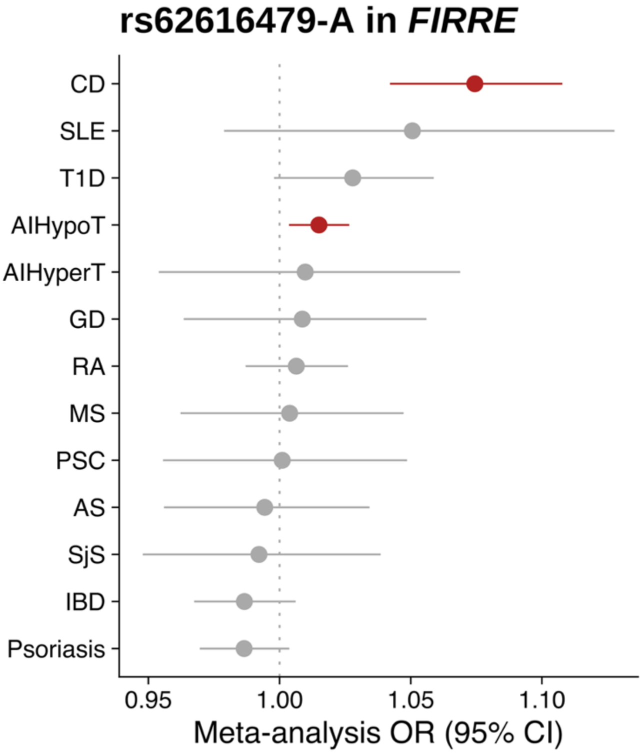



**Fig. S9.** Estimated effects of rs62616479-A on autoimmune diseases. Each autoimmune disease is listed on the y-axis. The meta-analyzed odds ratios are shown on the x-axis with 95% CIs. Effects with nominal significance (meta-analysis $P$-value $< 0.01$) are highlighted.

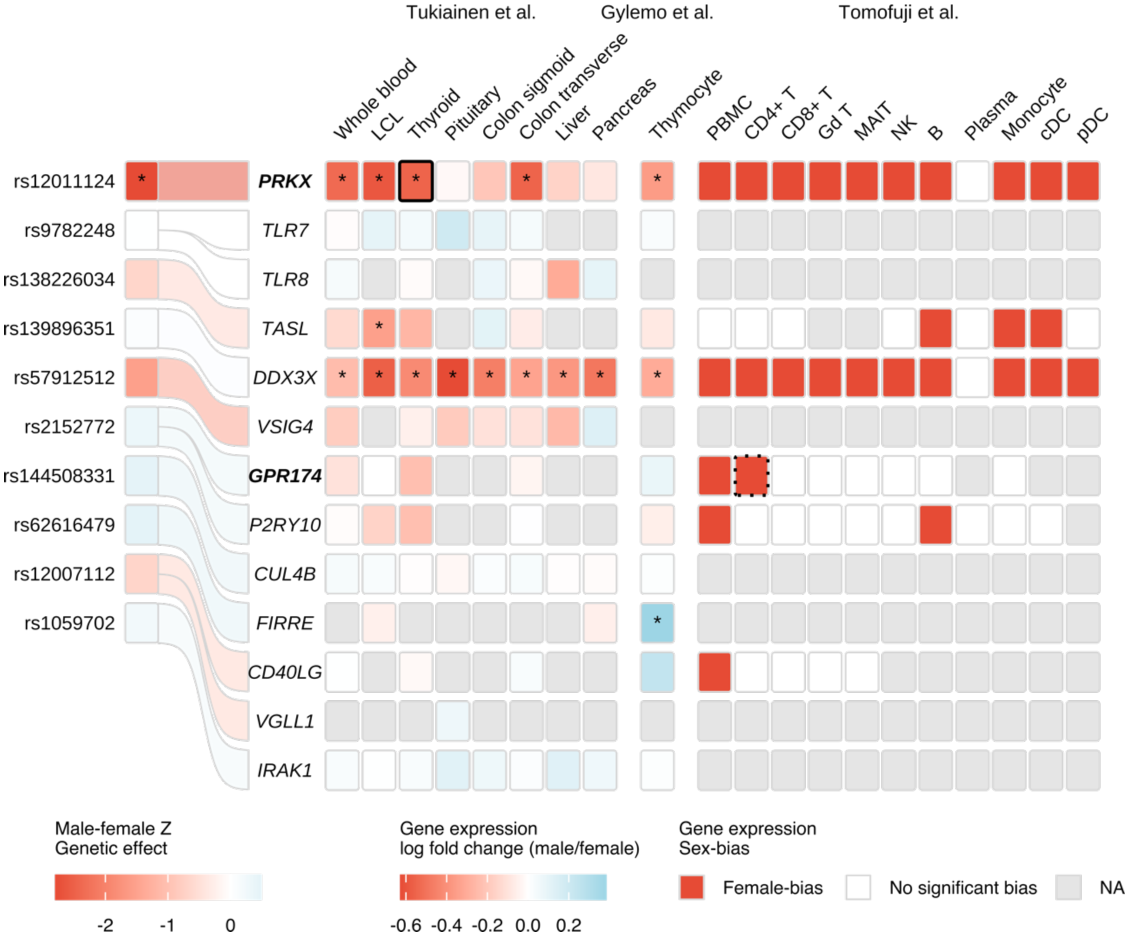


**Fig. S10.** Heatmap of sex-biased effects for 10 loci mapped to or near previously reported XCI escapees. The left panel shows the sex bias $Z$ score in genetic effect of each association; asterisks denote significant differences effects between sexes ($P$-value $< 0.01$). The right panel summarizes sex-biased gene expression for *PRKX* and *GPR174* in selected relevant tissues from Tukiainen et al.(*1*), thymocytes from Gylemo et al.(*2*), and immune cells from Tomofuji et al(*3*). Significant sex-biased expression was defined as $q$-value $< 0.01$ in Tukiainen et al. and Gylemo et al., and FDR $< 0.05$ in Tomofuji et al. Across all tiles, red indicates female-biased genetic effects or gene expression, whereas blue indicates male-biased effects or expression. Tissues or cell types with colocalization evidence are highlighted with bold outlines. The *GPR174* colocalization is indicated with a dashed outline because the colocalization dataset differs from the sex-biased gene-expression dataset.

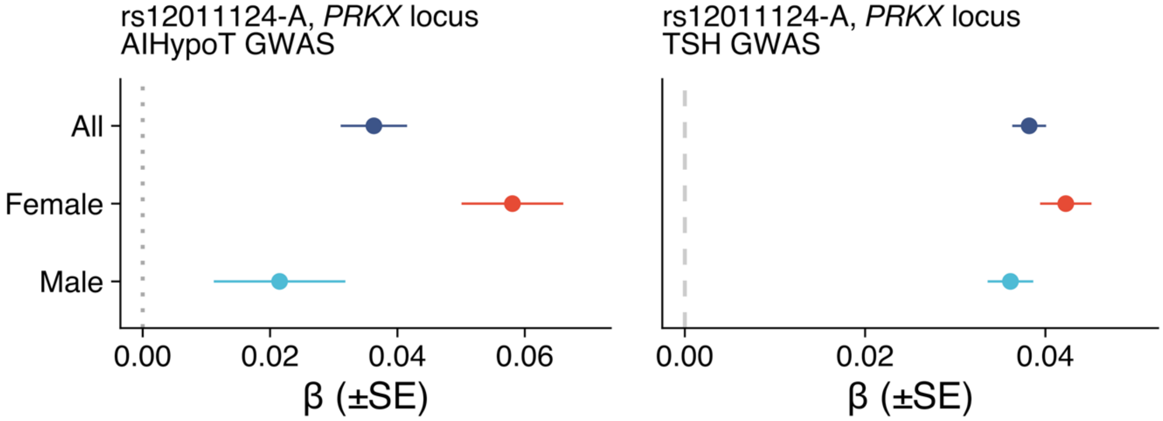


**Fig. S11.** Effect sizes of rs12011124-A at the *PRKX* locus for AIHypoT and TSH.

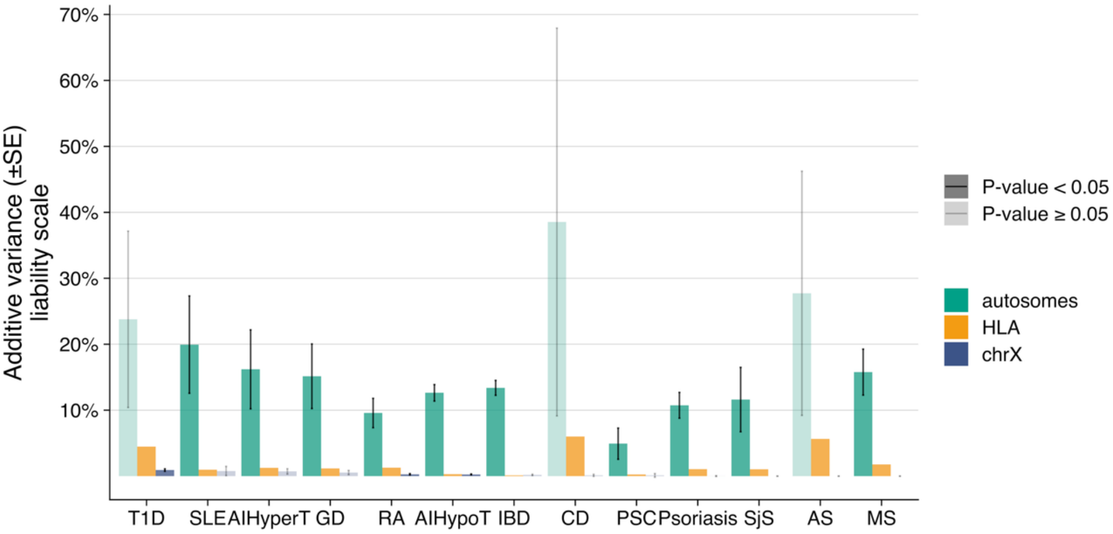


Fig. S12. Each bar represents the additive variance of non-HLA autosomes (green), top variants in HLA (orange), and X chromosome (chrX) (purple) in the sex-combined population for each autoimmune disease.
